# Maternal depressive and anxiety symptoms and infant and young child feeding in Bangladesh: assessing community, interviewer and reporting explanations in the 2022 Demographic and Health Survey

**DOI:** 10.64898/2026.12.17.26370789

**Authors:** Md Foysal Ahmed, Nabil Ahmed Uthso, Hossein Moradi Rekabdarkolaee

**Author notes:** **Corresponding author:** Md Foysal Ahmed, Bowling Green State University, Bowling Green, OH 43403, USA. **Changes in version 2:** Bootstrap *P* values for the changes between rungs now rest on 20,000 replicates instead of 500. The interviewer steps of the two minimum-meal-frequency associations, reported in version 1 as *q* = 0.039 and 0.037, have *q* = 0.060 and are no longer described as significant after adjustment. We also corrected the number of sampling strata, the PHQ-9 referral rule and the description of the clusters that inform rungs 2 and 3. No point estimate changed; the intervals in Supplementary Table S8 moved slightly.

## Abstract

Maternal depressive and anxiety symptoms may impair infant and young child feeding, but in household surveys the association between a mother’s symptoms and her report of her child’s diet can also arise from community conditions, from interviewers who record both, and from her tendency to endorse items. We related mothers’ Patient Health Questionnaire-9 (PHQ-9) and Generalized Anxiety Disorder-7 (GAD-7) scores to all eleven 2021 WHO/UNICEF feeding indicators in the cross-sectional 2022 Bangladesh Demographic and Health Survey (2,516 children aged 6–23 months; 899 aged 0–5 months) with design-based logistic regression. A design ladder then re-estimated each association within survey clusters, within clusters and interviewers, and with a reporting-volume proxy, and a cluster bootstrap tested the change between steps. Per 5-point higher PHQ-9 score, exclusive breastfeeding was 8.6 percentage points (pp) less prevalent (95 % CI 4.1, 13.2), sweet-beverage consumption 4.8 pp more prevalent and zero vegetable or fruit consumption 5.1 pp less prevalent; none of these changed significantly within clusters or interviewers. An association of GAD-7 with lower minimum meal frequency (−8.4 pp) shrank to −1.9 pp within clusters and interviewers; the interviewer step (3.7 pp; 95 % interval 0.9, 6.3) was not significant after adjustment for multiple comparisons (*q* = 0.060). Interviewers accounted for 13.3 % of the within-cluster variance in PHQ-9 scores. Higher PHQ-9 scores also went with higher minimum dietary diversity (3.8 pp; *q* = 0.052), an association that fell with the reporting proxy, mainly through sweet-drink reports. Neither score was associated with animal-source foods or minimum acceptable diet. Analyses that link survey mental-health scores to mother-reported feeding should account for interviewer and reporting effects.

## Introduction

Maternal depressive and anxiety symptoms are common in low- and lower-middle-income countries^(1)^ and are associated with poorer child growth, including in Bangladesh^(2,3)^. Feeding is one route from symptoms to growth, and two pathways predict different feeding practices. Through caregiving capacity, a mother with less energy and confidence may breastfeed less exclusively and feed less often and less responsively^(4)^; in most studies, perinatal depressive symptoms are associated with shorter and less exclusive breastfeeding^(5–7)^. Through household food access, food insecurity is associated with depression and stress^(8,9)^ and limits which foods a household can provide, so an association produced this way would reflect confounding rather than an effect of symptoms. Evidence on complementary feeding is mixed: depressive symptoms were associated with poorer feeding in Ethiopia and Nepal^(10,11)^, were not clearly associated with it in Ghana and Kenya^(12,13)^, and went with higher dietary diversity in the eastern Democratic Republic of Congo^(14)^ (Supplementary Table S25).

The 2022 Bangladesh Demographic and Health Survey (BDHS) was among the first Demographic and Health Surveys (DHS) to include the PHQ-9 and GAD-7 alongside the full set of 2021 WHO/UNICEF infant and young child feeding (IYCF) questions^(15,16)^. Analyses of the module have described the prevalence and correlates of symptoms^(17)^, their geography^(18)^ and their association with breastfeeding in four DHS countries^(19)^. Other analyses of the same survey examined selected IYCF indicators^(20)^, unhealthy foods^(21)^ and the geography of complementary feeding^(22)^.

In a DHS interview, however, three sources other than the mother’s symptoms can link her report of her symptoms to her report of her child’s diet. Households in a survey cluster share markets, prices, season and fieldwork dates. One interviewer records both the symptoms and the feeding, and interviewer effects on face-to-face survey measures are well documented^(23)^, including in DHS surveys^(24–26)^. And one respondent answers both sets of questions, so a general tendency to endorse items can link them^(27)^. Covariate adjustment and spatial random effects target measured confounders or smooth geographic structure; neither separates these sources, and spatial adjustment can itself behave counterintuitively^(28–30)^. The DHS fieldwork design offers leverage that is rarely used: one team visits each cluster, its interviews are shared among that team’s interviewers, and each interviewer works in many clusters, so cluster and interviewer contributions can be distinguished where a cluster’s interviews are split among interviewers; and the 24-hour recall list includes items unrelated to diet quality, so a respondent’s tendency to endorse items can be measured.

We hypothesised that higher symptom scores would be associated with poorer feeding, most clearly for the caregiving-sensitive indicators (exclusive breastfeeding and meal frequency), whereas associations with dietary diversity or animal-source foods would point to food access. Our objectives were (i) to estimate the associations of maternal PHQ-9 and GAD-7 scores with all eleven 2021 IYCF indicators in the BDHS 2022; (ii) to examine, with a design ladder checked by simulation, whether each association is sensitive to community, interviewer or respondent-reporting sources; and (iii) to quantify the share of symptom-score variance attributable to interviewers and the pattern of symptom-related over-reporting across recall items.

## Experimental methods

### Data source and study design

The BDHS 2022 is a nationally representative two-stage stratified cluster survey^(15)^. In the first stage, 675 enumeration areas (clusters) were selected with probability proportional to size within 23 strata, formed from the eight divisions and three types of residence (city corporation, other urban, rural); 674 were completed. The stratum variable in the released files combines the two urban types, which leaves the 16 strata used here for variance estimation. In the second stage, 45 households were selected per cluster, and ever-married women aged 15–49 years in a random subsample of 30 households per cluster received the long questionnaire, which contains the mental-health module and the feeding questions. Fieldwork ran from June to December 2022. This is a cross-sectional secondary analysis of the children’s, women’s and fieldworker recode files.

### Study population

Feeding questions refer to the youngest child under 2 years living with the mother. From the 8,784 children’s records, we kept living children with complete symptom scores and covariates whose mothers were currently married, because partner characteristics are covariates (Supplementary Table S2). The main sample comprised 2,516 children aged 6–23 months in 661 clusters. Of the eligible children, 36 (1.4 %) were excluded: 9 with an incomplete symptom score, 23 whose mothers were not currently married and 4 whose partner’s education was unknown. The same rules gave 899 infants aged 0–5 months, 1,554 children aged 12–23 months and 3,415 children aged 0–23 months for indicators defined at those ages. The analysis is complete-case.

### Exposures: maternal depressive and anxiety symptoms

The PHQ-9 and GAD-7 cover the previous 2 weeks and are scored 0–27 and 0–21^(31,32)^. In the BDHS, response options were shown with a pictorial scale, and interviewers offered a referral to women scoring 10 or more on the PHQ-9 or reporting any thoughts of self-harm^(15)^. Both scales have been validated as screening tools^(32,33)^, and their Bangla versions among university students^(34,35)^; we use them as continuous measures of symptoms, not as diagnoses. Associations are reported per 5 points of the raw score, the width of one severity band (1.53 and 1.66 weighted standard deviations of the PHQ-9 and GAD-7 in the main sample).

### Outcomes: infant and young child feeding indicators

We analysed all eleven 2021 WHO/UNICEF indicators^(16)^ as one outcome family: exclusive breastfeeding (EBF) and mixed milk feeding (MixMF) at 0–5 months; continued breastfeeding (CBF) at 12–23 months; minimum dietary diversity (MDD; at least five of eight food groups, breast milk included), minimum meal frequency (MMF), minimum acceptable diet (MAD), egg and/or flesh food (EFF), sweet beverage consumption (SwB), unhealthy food consumption (UFC) and zero vegetable or fruit consumption (ZVF) at 6–23 months; and bottle feeding (BoF) at 0–23 months. All are built from a 24-hour recall coded with DHS-8 conventions^(36)^. Before exclusions, our coding reproduced the survey report to within 0.07 pp for nine indicators and to within 0.39 pp for EBF and bottle feeding (Supplementary Table S3). The MDD prevalence among all eligible children (37.55 %) matches the report’s 37.6 %; the 37.5 % quoted below refers to the analytic sample.

### Covariates

The primary adjustment set follows DHS analyses of child feeding and is the same for every indicator: maternal age and its square, education and religion; partner’s age and education; wealth quintile, household size and number of children under 5 years; an index of media exposure (0–9); and the child’s age, sex, birth order and twin status. Coding media exposure as categories or adding squared terms for partner age and household size changed no log odds ratio by more than 0.027 (Supplementary Table S15).

### Ethics

This study was conducted according to the guidelines laid down in the Declaration of Helsinki. It is a secondary analysis of de-identified BDHS 2022 data. The survey protocol was reviewed and approved by the ICF Institutional Review Board and by the Bangladesh Medical Research Council^(15)^. Verbal informed consent was obtained from all respondents before interview, following the standard DHS procedure in which the interviewer reads a prescribed consent statement and records the respondent’s agreement. The data contain no names or addresses, and cluster coordinates are randomly displaced. The DHS Program authorized the use of the data for this registered research project on 2 October 2026. Because the analysis used only anonymized data obtained under the DHS terms of use, no additional ethical approval was sought.

### Statistical analysis

All survey regressions accounted for the sampling weights, clustering and stratification; we specified the design on the full file of children’s records and then restricted it to each analysis sample, so that variances treat each sample as a domain^(37)^. All tests were two-sided.

#### Primary analysis

For each indicator and score we fitted a design-based logistic regression by weighted pseudo-likelihood with Taylor-linearized variance (22 models). We report the odds ratio (OR) per 5 points and an average marginal difference in prevalence: the average change in predicted prevalence, in percentage points (pp), when every mother’s score is raised by 5 points and the covariates keep their observed values. Its interval uses full linearization, which also accounts for sampling of the covariate distribution (Supplementary Section S3.1). The 22 tests form one Benjamini–Hochberg family^(38)^; *q* denotes the adjusted *P* value, and we call associations with *q* < 0.05 robust to multiplicity.

#### Design ladder

Let *y_i_* be an indicator for child *i*, *s_i_* the mother’s underlying symptom level and *z_i_* her recorded score. The child lives in cluster *k*(*i*) and the mother was interviewed by interviewer *j*(*i*):

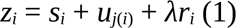

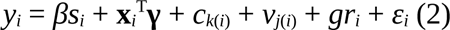

Here *c_k_* collects community conditions (prices, markets, season, local shocks); *u_j_* and *v_j_* are interviewer shifts in the recorded score and the recorded outcome; and *r_i_* is the respondent’s tendency to endorse items, which raises both her score (*λ* > 0) and the items she reports (*g*). Besides *β*, an association between *z* and *y* can arise from correlation between *s* and *c* (community confounding), from correlated interviewer shifts *u* and *v* (an interviewer artefact) and from *λg* ≠ 0 (reporting). The ladder estimates the *z*–*y* slope in four steps (rungs) with survey-weighted linear probability models, used because logistic models with several hundred fixed effects are biased by the many incidental parameters (unweighted conditional logistic regressions give a within-cluster check on the OR scale; Supplementary Table S9). Each model adjusts for **x** and adds, in turn: (1) nothing (*pooled*); (2) cluster fixed effects, which absorb *c*; (3) cluster and interviewer fixed effects, which also absorb *u* and *v*; and (4) a *reporting-volume proxy* for *r*: the number of the ten recall items outside the eight MDD food groups that a mother endorsed. The proxy drops sweet and sweetenable drinks for SwB, and sweets and fried snacks for UFC, so that it never shares items with its outcome (Supplementary Section S3.2). Rung 3 can be estimated because a team’s interviewers share each cluster’s interviews (on average 2.66 interviewers per cluster, of 102 in the main sample) and each interviewer works in many clusters. In the main sample, 592 clusters contained at least two children, and 1,353 children were in cluster–interviewer cells with at least two children. Fixed effects were absorbed by alternating projections, and standard errors remain design-based. Because every rung uses the same children, the rung estimates are correlated; we therefore estimated each change between rungs, with its interval, from 20,000 Rao–Wu bootstrap replicates in which all rungs are re-estimated^(39)^. Bootstrap *P* values for the 23 stepwise changes (rungs 2−1, 3−2 and 4−3) were adjusted by the Benjamini–Hochberg procedure^(38)^.

Each source leaves its own signature. Community confounding changes the estimate between rungs 1 and 2, and an interviewer artefact between rungs 2 and 3. A reporting tendency, which neither set of fixed effects removes, persists through rung 3 and moves only at rung 4. Fixed effects also remove true between-group variation in *s*, which raises the share of the remaining score variation that is due to *r*, so a reporting bias grows slightly from rung 1 to rung 3. Interviewer shifts *u* in the recorded score act as measurement error: a true effect is attenuated on rungs 1–2 and recovered on rung 3. We read these signatures from the bootstrap intervals of the changes, not from the point estimates.

#### Assumptions behind the ladder

A change between rungs does not by itself identify the source of a bias: each reading rests on an assumption, and each step needs enough variation in the survey design. (i) A change from rung 1 to rung 2 is read as community confounding, but the same change arises if the association genuinely differs between and within clusters, or if within-cluster differences in scores carry more measurement error than between-cluster differences; the decomposition into within- and between-cluster components (Supplementary Table S9) shows which component carries an association, not why. (ii) Rung 3 assumes that, within a cluster, which interviewer saw which mother is unrelated to her true symptoms and her child’s diet; the balance check described below tests this only for measured characteristics. (iii) Rung 4 assumes that the proxy measures the reporting tendency and not real feeding; because this is the weakest assumption, we compared proxies built from different recall items and from questions outside the recall list. (iv) Equations (1) and (2) assume that the three sources add; an interviewer whose recording depended on a respondent’s tendency to endorse items, for example, would blur the distinction between rungs 3 and 4. (v) Rungs 2 and 3 use only clusters with at least two children, and separating interviewers from clusters needs clusters in which several interviewers worked; this variation is thin for the infant indicators. Where these conditions are doubtful, a change between rungs shows that an association is sensitive to a source, not that the source explains it, and we use the ladder as a diagnostic rather than a correction. The simulation below shows the signatures when the assumptions hold; it cannot show that they hold in the survey.

#### Calibrated simulation

We simulated 1,000 surveys per scenario with the main sample’s cluster sizes (661 clusters, 2,516 children) and a fieldwork structure of 20 teams of five interviewers, in which each cluster is visited by one team and each mother is interviewed by a randomly chosen team member. Three quantities were calibrated to the data: the standard deviation of the recorded score, the interviewer share of within-cluster score variance (13.3 % among all women; 14.8 % when re-estimated in simulated surveys with the main sample’s small clusters) and MDD prevalence. The artefact strengths and the proxy’s reliability (0.5) are assumptions, which we varied (Supplementary Table S24). The six scenarios had no true effect with no artefact, community confounding, an interviewer artefact or a reporting tendency, and a true effect of −5 pp per 5 points with no artefact and with all three (Supplementary Section S3.3); for each rung we recorded bias, empirical standard deviation, coverage of nominal 95 % intervals and root-mean-squared error.

#### Interviewer variance and reporting checks

Among all 19,930 long-questionnaire women with complete scores, interviewed by 102 interviewers in 674 clusters, we compared the variance in PHQ-9 and GAD-7 explained by cluster fixed effects with that explained by cluster and interviewer fixed effects. Because a cluster’s interviews are split among interviewers, interviewer differences within clusters cannot reflect geography, but they could reflect which mothers each interviewer saw. We therefore repeated the comparison for characteristics that the interview cannot change (age, education, religion, parity, household size, wealth and relationship to the household head) against a permutation null that shuffles interviewer labels within clusters. A shared reporting tendency predicts that higher scores go with more endorsed items of every kind. We estimated the PHQ-9 association with each of the 25 recall items endorsed for at least 50 children, and with the total number endorsed, without and with interview month, because fieldwork spanned fruit seasons. To see whether the tendency is general, we grouped the items (sweet or sweetenable drinks; sweets and snacks; other items outside the food groups; food-group items) and re-estimated rung 4 with proxies that leave out the sweet drinks and with two proxies outside the recall list (wife-beating justification items answered yes; child illness symptoms), which also give the infant indicators a fourth rung. Current symptoms cannot cause events at birth, so early initiation of breastfeeding, reported size at birth, facility birth and four or more antenatal visits served as pre-exposure outcomes. Finally, as a benchmark for the indicators built from the recall list, we computed the change that uniform over-reporting alone would produce if a 5-point higher score multiplied the expected (Poisson) count of every item by the measured ratio for total items while diet was unchanged (Supplementary Section S3.4).

#### Sensitivity and secondary analyses

Supplementary Table S1 lists every further analysis, its purpose and where it is reported. We added extended covariates and child illness, entered both scores in one model, used binary cut-offs and raw-score contrasts, and computed E-values^(40)^ and Cinelli–Hazlett robustness values^(41)^. We split each score into within- and between-area components^(42)^, fitted unweighted conditional (within-cluster) logistic regressions, and refitted the indicators with the fewest events per parameter with Firth’s penalized likelihood^(43,44)^. The PHQ-9–MDD association was the focus of an earlier version of this analysis, so we label the checks on it as post hoc: sequential adjustment on the linear-probability scale; the food-group count and its cut-offs; a specification curve of 216 specifications with joint inference from a null-imposed cluster bootstrap^(39,45)^; and double/debiased machine learning (DML) with cluster-grouped cross-fitting^(46)^. For geography we fitted BYM2 models (a reparameterized Besag–York–Mollié model) with an independent cluster effect^(47,48)^ on the queen-contiguity district graph and on a 4-nearest-neighbour graph, applied Spatial+ filtering^(49)^, and fitted a district Mundlak model and an interaction with a district food-insecurity vulnerability index^(50)^.

#### Sample size

The sample size was fixed by the survey. From the design-based standard errors, the minimum detectable OR per 5 points with 80 % power and two-sided *α* = 0.05 was 1.22–1.29 for the indicators at 6–23 months and 1.41–1.67 among infants, so the study could detect moderate associations per severity band but not small associations among infants.

#### Software

Analyses used Python 3.13 with NumPy 2.5, pandas 3.0, SciPy 1.18, statsmodels 0.15, scikit-learn 1.9, PyMC 6.4^(51)^, ArviZ 1.3, GeoPandas 1.2 and Matplotlib 3.11. Seeds are fixed in the code. Use of AI tools in writing and checking the analysis code is declared in the Acknowledgements.

## Results

### Sample and symptoms

Among the 2,516 mothers of children aged 6–23 months, the weighted mean PHQ-9 score was 2.96 (SD 3.27); 28.1 % scored 0, 24.3 % scored 5 or more and 3.9 % (104 mothers) scored 10 or more (Supplementary Fig. S1). The mean GAD-7 score was 2.69 (SD 3.01), and the two scores correlated at *r* = 0.70. Mothers with higher scores were less often educated to higher level, and their children were more often reported ill in the previous 2 weeks (Table 1).

**Table 1.**
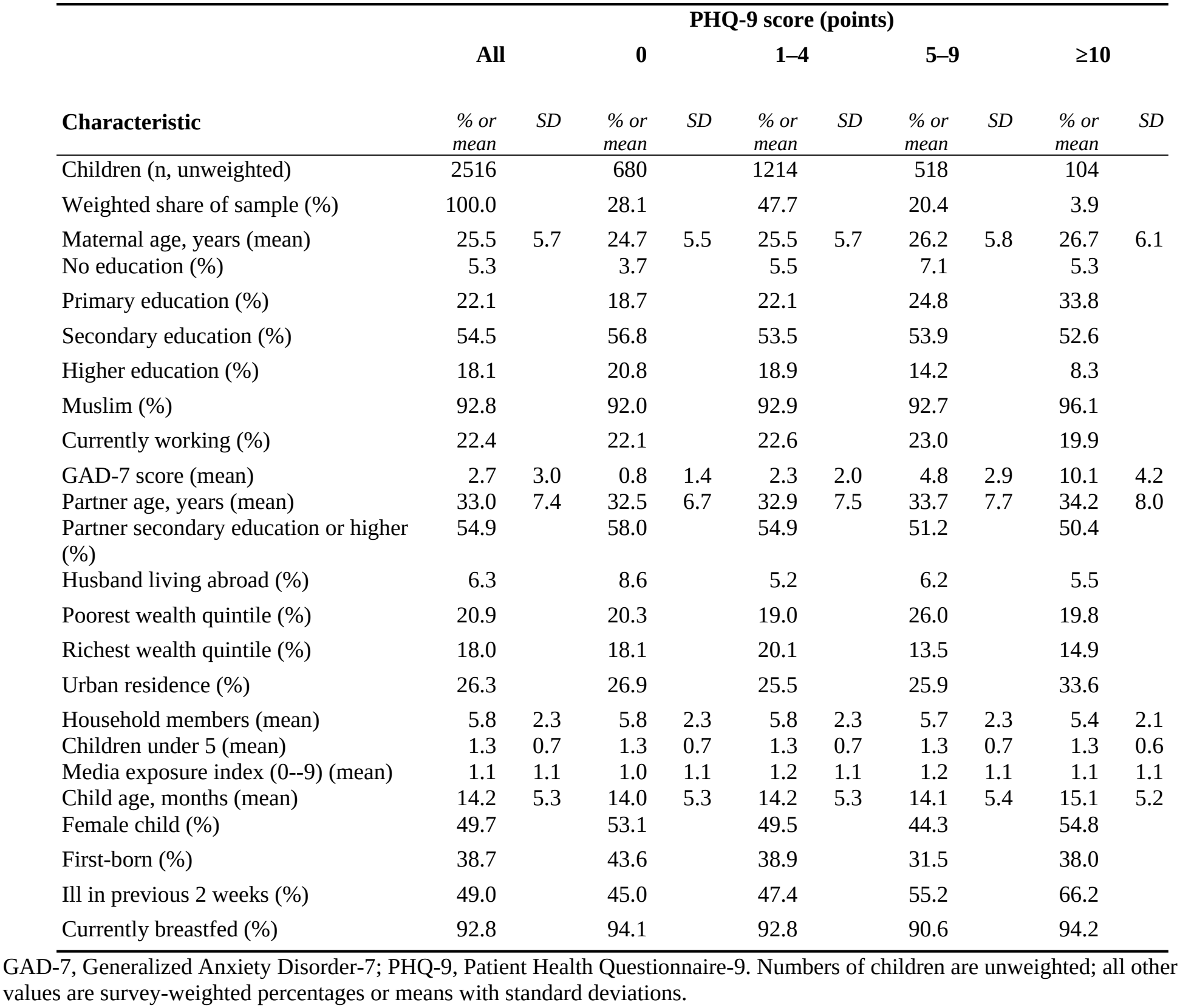
Characteristics of the main sample (children aged 6–23 months) by maternal Patient Health Questionnaire-9 (PHQ-9) score.

|  | **PHQ-9 score (points)** |  |  |  |  |  |  |  |  |  |
|  | **All** |  | **0** |  | **1–4** |  | **5–9** |  | **≥10** |  |
| **Characteristic** | *% or mean* | *SD* | *% or mean* | *SD* | *% or mean* | *SD* | *% or mean* | *SD* | *% or mean* | *SD* |
|---|---|---|---|---|---|---|---|---|---|---|
| Children (n, unweighted) | 2516 |  | 680 |  | 1214 |  | 518 |  | 104 |  |
| Weighted share of sample (%) | 100.0 |  | 28.1 |  | 47.7 |  | 20.4 |  | 3.9 |  |
| Maternal age, years (mean) | 25.5 | 5.7 | 24.7 | 5.5 | 25.5 | 5.7 | 26.2 | 5.8 | 26.7 | 6.1 |
| No education (%) | 5.3 |  | 3.7 |  | 5.5 |  | 7.1 |  | 5.3 |  |
| Primary education (%) | 22.1 |  | 18.7 |  | 22.1 |  | 24.8 |  | 33.8 |  |
| Secondary education (%) | 54.5 |  | 56.8 |  | 53.5 |  | 53.9 |  | 52.6 |  |
| Higher education (%) | 18.1 |  | 20.8 |  | 18.9 |  | 14.2 |  | 8.3 |  |
| Muslim (%) | 92.8 |  | 92.0 |  | 92.9 |  | 92.7 |  | 96.1 |  |
| Currently working (%) | 22.4 |  | 22.1 |  | 22.6 |  | 23.0 |  | 19.9 |  |
| GAD-7 score (mean) | 2.7 | 3.0 | 0.8 | 1.4 | 2.3 | 2.0 | 4.8 | 2.9 | 10.1 | 4.2 |
| Partner age, years (mean) | 33.0 | 7.4 | 32.5 | 6.7 | 32.9 | 7.5 | 33.7 | 7.7 | 34.2 | 8.0 |
| Partner secondary education or higher (%) | 54.9 |  | 58.0 |  | 54.9 |  | 51.2 |  | 50.4 |  |
| Husband living abroad (%) | 6.3 |  | 8.6 |  | 5.2 |  | 6.2 |  | 5.5 |  |
| Poorest wealth quintile (%) | 20.9 |  | 20.3 |  | 19.0 |  | 26.0 |  | 19.8 |  |
| Richest wealth quintile (%) | 18.0 |  | 18.1 |  | 20.1 |  | 13.5 |  | 14.9 |  |
| Urban residence (%) | 26.3 |  | 26.9 |  | 25.5 |  | 25.9 |  | 33.6 |  |
| Household members (mean) | 5.8 | 2.3 | 5.8 | 2.3 | 5.8 | 2.3 | 5.7 | 2.3 | 5.4 | 2.1 |
| Children under 5 (mean) | 1.3 | 0.7 | 1.3 | 0.7 | 1.3 | 0.7 | 1.3 | 0.7 | 1.3 | 0.6 |
| Media exposure index (0--9) (mean) | 1.1 | 1.1 | 1.0 | 1.1 | 1.2 | 1.1 | 1.2 | 1.1 | 1.1 | 1.1 |
| Child age, months (mean) | 14.2 | 5.3 | 14.0 | 5.3 | 14.2 | 5.3 | 14.1 | 5.4 | 15.1 | 5.2 |
| Female child (%) | 49.7 |  | 53.1 |  | 49.5 |  | 44.3 |  | 54.8 |  |
| First-born (%) | 38.7 |  | 43.6 |  | 38.9 |  | 31.5 |  | 38.0 |  |
| Ill in previous 2 weeks (%) | 49.0 |  | 45.0 |  | 47.4 |  | 55.2 |  | 66.2 |  |
| Currently breastfed (%) | 92.8 |  | 94.1 |  | 92.8 |  | 90.6 |  | 94.2 |  |

GAD-7, Generalized Anxiety Disorder-7; PHQ-9, Patient Health Questionnaire-9. Numbers of children are unweighted; all other values are survey-weighted percentages or means with standard deviations.

### Associations with the feeding indicators

Six of the 22 tests, covering four indicators, were robust to multiplicity (Table 2). Two indicators behaved as the caregiving hypothesis predicted. Per 5-point higher PHQ-9 score, EBF was lower (OR 0.64; 95 % CI 0.50, 0.82; −8.6 pp), and MMF was lower with either score (GAD-7 OR 0.69, 95 % CI 0.58, 0.81; PHQ-9 OR 0.79, 95 % CI 0.67, 0.92). Both scores were also associated with more sweet-beverage consumption (PHQ-9 OR 1.26; GAD-7 OR 1.30). Two associations ran *opposite* to the hypothesis. Higher PHQ-9 went with fewer children eating no vegetable or fruit (OR 0.80; 95 % CI 0.69, 0.92) and with higher MDD (OR 1.20; 95 % CI 1.03, 1.40; 3.8 pp), although the MDD association fell short of the multiplicity threshold (*q* = 0.052). Neither score was associated with the food-access indicators (EFF, MAD) or with UFC, CBF, MixMF or BoF (all *q* ≥ 0.535).

**Table 2.** Associations of maternal depressive (PHQ-9) and anxiety (GAD-7) symptom scores with the eleven WHO/UNICEF 2021 infant and young child feeding indicators, 2022 Bangladesh Demographic and Health Survey

|  |  |  |  | **PHQ-9, per 5 points** |  |  |  | **GAD-7, per 5 points** |  |  |  |
| **Indicator** | **Age<br>(months)** | ***n*** | **Prevalence<br>(%)** | OR | 95 % CI | pp | *q* | OR | 95 % CI | pp | *q* |
|---|---|---|---|---|---|---|---|---|---|---|---|
| Exclusive breastfeeding (EBF) | 0–5 | 899 | 53.2 | 0.64 | 0.50, 0.82 | −8.6 | 0.004 | 0.76 | 0.55, 1.06 | −5.3 | 0.286 |
| Mixed milk feeding (MixMF) | 0–5 | 899 | 21.8 | 1.09 | 0.80, 1.48 | 1.4 | 0.670 | 1.05 | 0.73, 1.50 | 0.7 | 0.806 |
| Continued breastfeeding (CBF) | 12–23 | 1,554 | 90.7 | 0.90 | 0.70, 1.16 | −0.8 | 0.670 | 1.07 | 0.79, 1.44 | 0.5 | 0.725 |
| Minimum dietary diversity (MDD) | 6–23 | 2,516 | 37.5 | 1.20 | 1.03, 1.40 | 3.8 | 0.052 | 1.13 | 0.96, 1.34 | 2.6 | 0.338 |
| Minimum meal frequency (MMF) | 6–23 | 2,516 | 65.6 | 0.79 | 0.67, 0.92 | −5.3 | 0.011 | 0.69 | 0.58, 0.81 | −8.5 | <0.001 |
| Minimum acceptable diet (MAD) | 6–23 | 2,516 | 29.7 | 0.95 | 0.81, 1.12 | −0.9 | 0.670 | 0.95 | 0.80, 1.13 | −1.0 | 0.670 |
| Egg and/or flesh food (EFF) | 6–23 | 2,516 | 62.0 | 0.95 | 0.81, 1.10 | −1.1 | 0.670 | 0.94 | 0.79, 1.12 | −1.3 | 0.670 |
| Sweet beverage (SwB) | 6–23 | 2,516 | 31.5 | 1.26 | 1.10, 1.46 | 4.8 | 0.008 | 1.30 | 1.10, 1.53 | 5.4 | 0.010 |
| Unhealthy food (UFC) | 6–23 | 2,516 | 49.2 | 1.02 | 0.89, 1.18 | 0.6 | 0.773 | 0.93 | 0.80, 1.09 | −1.5 | 0.670 |
| Zero vegetable or fruit (ZVF) | 6–23 | 2,516 | 46.2 | 0.80 | 0.69, 0.92 | −5.1 | 0.008 | 0.91 | 0.78, 1.05 | −2.2 | 0.426 |
| Bottle feeding (BoF) | 0–23 | 3,415 | 21.8 | 1.09 | 0.94, 1.26 | 1.4 | 0.535 | 1.06 | 0.90, 1.25 | 1.0 | 0.670 |

BoF, bottle feeding; CBF, continued breastfeeding; EBF, exclusive breastfeeding; EFF, egg and/or flesh food; GAD-7, Generalized Anxiety Disorder-7; MAD, minimum acceptable diet; MDD, minimum dietary diversity; MixMF, mixed milk feeding; MMF, minimum meal frequency; OR, odds ratio; PHQ-9, Patient Health Questionnaire-9; pp, percentage points; SwB, sweet beverage consumption; UFC, unhealthy food consumption; ZVF, zero vegetable or fruit consumption. Each row gives a design-based logistic regression with the primary covariates (survey weights, clustering and stratification). *n*, children (unweighted); prevalence, survey-weighted; OR per 5-point higher score; pp, average marginal difference in prevalence when every mother's score is raised by 5 points (intervals in Supplementary Table S5); *q*, Benjamini–Hochberg-adjusted *P* value across all 22 tests (two-sided).

PHQ-9 was not associated with current breastfeeding at 6–23 months (OR 0.92; 95 % CI 0.73, 1.16). The MDD OR was 1.21 after adjustment for breastfeeding and 1.19 (95 % CI 1.01, 1.40) among the 2,349 breastfed children, so it does not run through the breast-milk food group. Binary cut-offs gave the same directions (Supplementary Table S6), and contrasts between raw scores were close to linear: the EBF difference was −8.7 pp from 0 to 5 points and −8.6 pp from 5 to 10 (Supplementary Table S20).

### Simulation: each source leaves a signature

The simulation reproduced the expected signatures (Fig. 1; Supplementary Table S23). With no artefact, every rung was unbiased with near-nominal coverage. Community confounding biased the pooled estimate (−1.7 pp; coverage 79 %), and the bias disappeared within clusters (0.0 pp). An interviewer artefact survived cluster fixed effects (−1.9 and −1.7 pp) and disappeared within interviewers (0.0 pp). A reporting tendency produced a positive bias that grew across rungs 1–3 (1.9, 2.2 and 2.4 pp) and fell only with the proxy (1.3 pp). The proxy removed about half of it because its assumed reliability was 0.5: across reliabilities of 0.25–0.90 it removed 0.24–0.89 of the bias, and a proxy that also counts real feeding removed part of a true effect (−1.0 pp at a loading of 0.5; Supplementary Table S24). A true effect of −5 pp was attenuated on rungs 1–2 (−4.4 pp) and recovered on rung 3 (−4.9 pp). With all artefacts together no rung was unbiased: the pooled estimate (−5.6 pp) came closest to the truth only because biases of opposite sign cancelled, and rung 3 (−2.0 pp) carried the reporting bias.

**Fig. 1.**
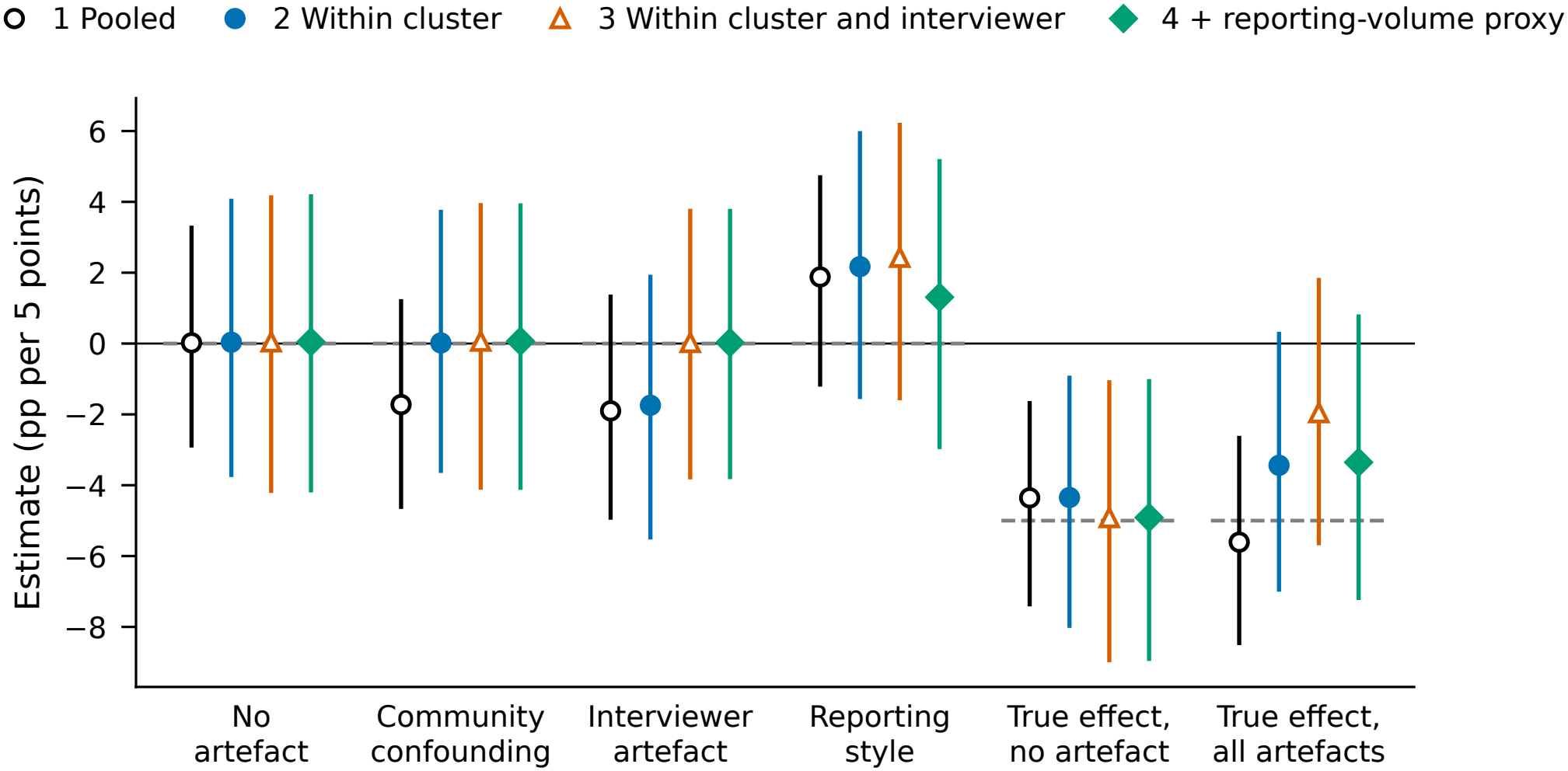
Calibrated simulation of the design ladder (1,000 simulated surveys per scenario). Points are mean estimates of the difference in prevalence (pp per 5-point higher score) and bars the 2.5th–97.5th percentiles of the estimates on each rung; dashed lines mark the true effect (zero in the first four scenarios, −5 pp per 5 points in the last two). Rungs: 1, pooled; 2, within cluster; 3, within cluster and interviewer; 4, plus the reporting-volume proxy. Estimates are from survey-weighted linear probability models. Community confounding changes the estimate between rungs 1 and 2, an interviewer artefact between rungs 2 and 3, and a reporting tendency persists to rung 3 and moves only with the proxy (rung 4).

### The design ladder in the survey

Fig. 2 and Supplementary Table S7 give the rung estimates, and Supplementary Table S8 the bootstrap intervals for the changes between rungs. The EBF association held: −8.6, −11.5 and −8.4 pp on rungs 1–3, with no change distinguishable from zero. The final interval was wide (−17.5, 0.7) because few clusters contributed more than one infant. The SwB association also held, with no significant change between any rungs (PHQ-9: 4.9, 4.7, 6.0 and 5.7 pp), and so did the ZVF association through rung 3 (−5.1 to −5.9 pp).

**Fig. 2.**
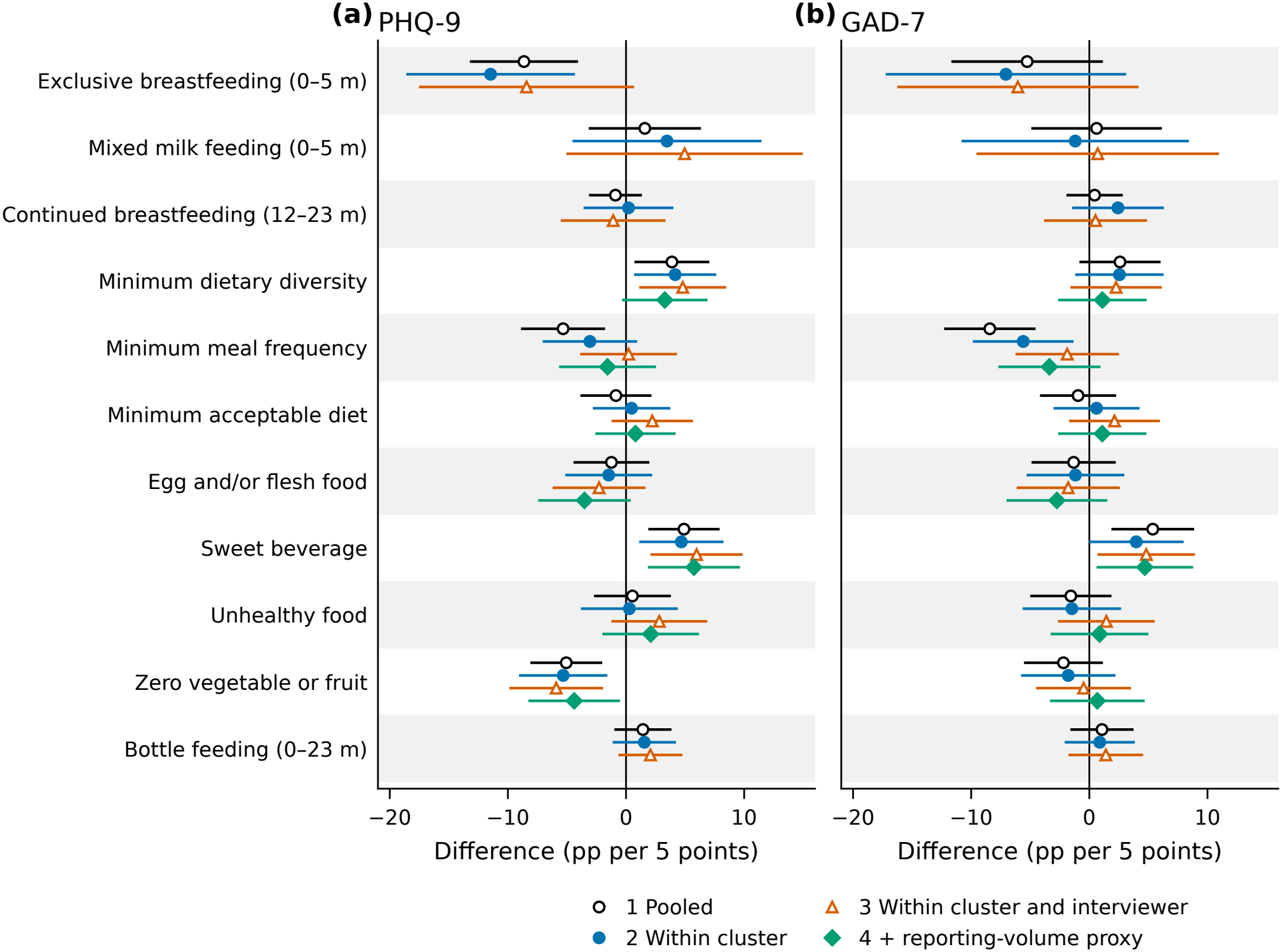
The design ladder in the 2022 Bangladesh Demographic and Health Survey: differences in prevalence (pp) per 5-point higher (a) Patient Health Questionnaire-9 (PHQ-9) and (b) Generalized Anxiety Disorder-7 (GAD-7) score, with 95 % CI, from survey-weighted linear probability models with the primary covariates and design-based standard errors. Rung 1, pooled; rung 2, cluster fixed effects; rung 3, cluster and interviewer fixed effects; rung 4, rung 3 plus the reporting-volume proxy, shown for the seven indicators at 6–23 months. Sample sizes are in Table 2; bootstrap intervals for the changes between rungs are in Supplementary Table S8.

The GAD-7–MMF association shrank in two steps whose bootstrap intervals excluded zero: from −8.4 pp pooled to −5.6 pp within clusters (change 2.8 pp; 95 % interval 0.3, 5.4) and to −1.9 pp within interviewers (3.7 pp; 95 % interval 0.9, 6.3). After Benjamini–Hochberg adjustment neither step was significant (interviewer step *q* = 0.060; community step *q* = 0.077), although the total change from rung 1 to rung 3, which was not in that family of tests, was 6.6 pp (95 % interval 3.0, 9.9). The PHQ-9–MMF association showed a similar interviewer step (3.3 pp; 95 % interval 0.6, 5.9; *q* = 0.060). Consistent with this, MMF loaded on the between-cluster component of GAD-7 (OR per 5 points 0.41 between *v.* 0.74 within clusters; Supplementary Table S9). The proxy moved the GAD-7 estimate back to −3.4 pp (95 % CI −7.7, 0.9), so a residual association of this size cannot be excluded. The PHQ-9–MDD association rose from 3.9 to 4.8 pp across rungs 1–3, a change indistinguishable from zero (0.9 pp; 95 % interval −2.3, 4.0), and fell to 3.3 pp (95 % CI −0.3, 6.9) with the proxy (change −1.5 pp; 95 % interval −2.6, −0.4). The proxy moved every other bootstrapped association at 6–23 months by a similar amount (1.2 to 1.8 pp; ZVF to −4.4 pp, 95 % CI −8.3, −0.5), but not the SwB association, whose proxy excludes sweet drinks.

### Interviewers and reporting

Interviewers accounted for a substantial share of recorded symptoms (Fig. 3(a)). Cluster fixed effects explained 14.7 % of PHQ-9 variance; adding interviewer fixed effects raised this to 26.0 % (*F*(82, 19,174) = 35.9). Interviewers thus accounted for 13.3 % of the within-cluster variance in PHQ-9 and 14.2 % in GAD-7. Across interviewers, the share of women recorded with a PHQ-9 score of 0 ranged from 0 % to 64 % (median 19 %). Characteristics that the interview cannot change showed little such pattern (Supplementary Table S14): interviewers explained at most 0.7 percentage points more of their within-cluster variance than random assignment would (religion, wealth and household size), against 12.9 points for PHQ-9.

**Fig. 3.**
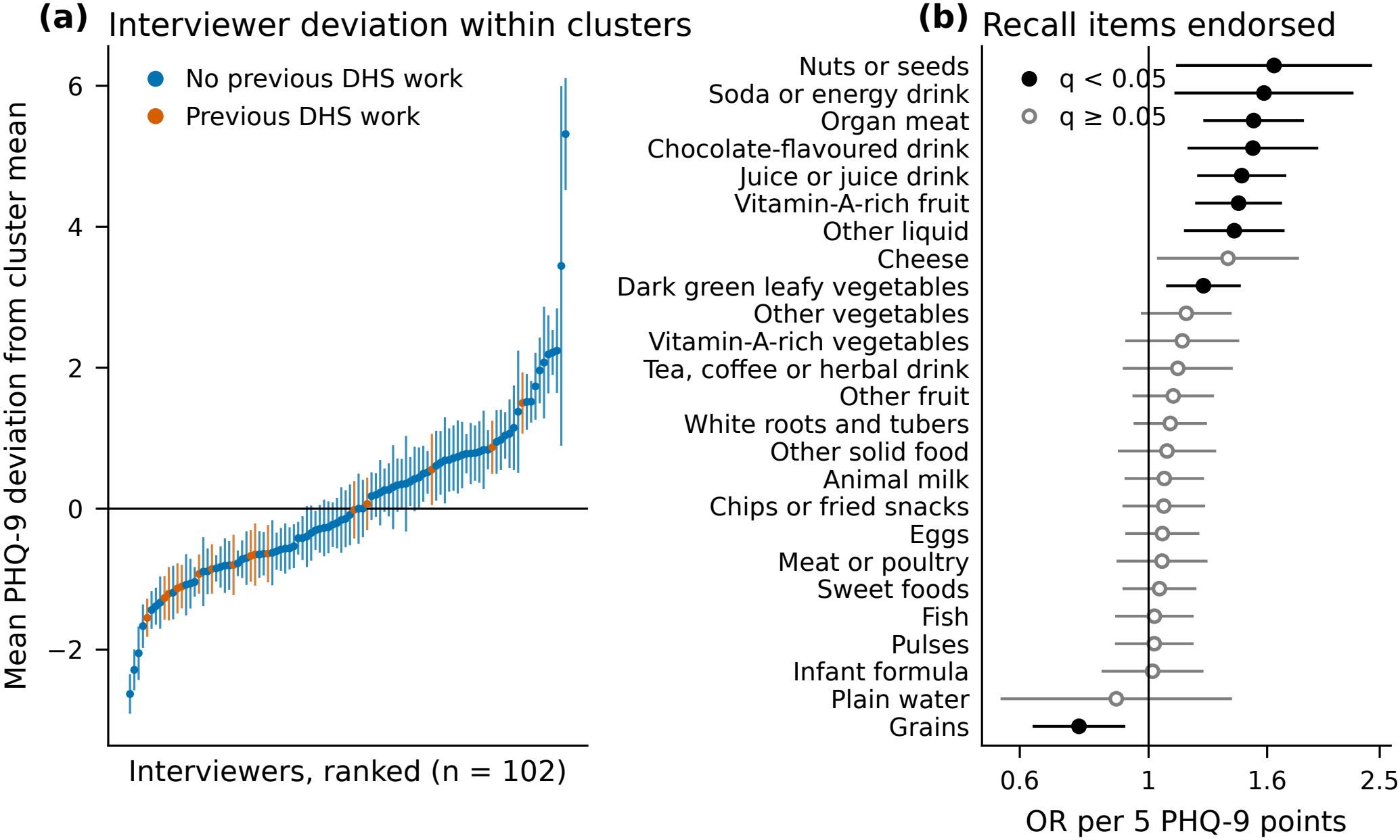
Interviewer and reporting patterns. (a) Mean deviation of recorded Patient Health Questionnaire-9 (PHQ-9) scores from the cluster mean for each of the 102 interviewers (19,930 women), with 95 % CI, coloured by previous DHS fieldwork (range −2.6 to 5.3 points). (b) OR per 5-point higher PHQ-9 score for reporting each 24-hour recall item for children aged 6–23 months, from survey-weighted logistic regressions with the primary covariates, with 95 % CI; filled markers, Benjamini–Hochberg *q* < 0.05 across the 25 items. DHS, Demographic and Health Surveys; OR, odds ratio.

Higher PHQ-9 scores went with endorsing more recall items (Fig. 3(b); Supplementary Table S10). Of 25 items, 23 had OR above 1 (sign test *P* < 0.001), and the total number endorsed rose by 6 % per 5 points (mean ratio 1.06; 95 % CI 1.03, 1.10). The largest ORs included drinks such as soda (1.58) and chocolate-flavoured drinks (1.51), as well as nuts and organ meat; only plain water and staple grains (0.76), which most children receive, were reported less often. Grouped, the excess lay mainly in sweet or sweetenable drinks (mean ratio 1.32; 95 % CI 1.20, 1.44); it was absent for sweets and snacks (1.03) and for water, broth and other foods (1.01), and small for food-group items (1.06; 95 % CI 1.02, 1.10; Supplementary Table S11). Interview month did not explain the pattern (22 of 25 items above 1; mean ratio 1.06); the vitamin-A-rich fruit OR, for example, was 1.43 without and 1.38 (95 % CI 1.16, 1.64) with interview month.

Adjusting for the reporting-volume proxy (Supplementary Table S12) attenuated the MDD association (OR 1.20 to 1.14; 95 % CI 0.98, 1.33) and the ZVF association (0.80 to 0.83; 95 % CI 0.72, 0.96), but not the SwB association (1.26 to 1.26). These moves came mainly from the proxy’s sweet-drink items: with a proxy that leaves them out, rung 4 gave 4.2 pp (95 % CI 0.6, 7.9) for MDD and −5.5 pp (95 % CI −9.4, −1.5) for ZVF, and the change from rung 3 was no longer distinguishable from zero (MDD −0.6 pp; 95 % interval −1.3, 0.2; Supplementary Table S13). PHQ-9 was not associated with that proxy (mean ratio 1.01; 95 % CI 0.98, 1.05) or, at 6–23 months, with the wife-beating items (1.03); it was associated with the child-illness proxy (1.19), but these two proxies moved no PHQ-9 estimate by more than 0.9 and 0.6 pp, respectively (EBF −9.3 and −8.4 pp). Under the uniform over-reporting benchmark, reporting alone could produce −2.1 pp of the −8.6 pp EBF difference (24 %; 38 % at the upper limit of the item ratio), −2.2 of −5.1 pp for ZVF (43 %) and 1.6 of 4.8 pp for SwB (33 %); because over-endorsement was not uniform, these are benchmarks, not bounds. None of the 8 pre-exposure associations survived multiplicity (smallest *q* = 0.15, GAD-7 and four or more antenatal visits; Supplementary Table S16).

### Sensitivity analyses

Extended covariates did not weaken the main associations (Supplementary Table S15): among the children with complete extended covariates, the EBF OR moved from 0.64 with the primary covariates to 0.58, and the MDD OR from 1.21 to 1.26. With both scores in one model, ZVF tracked depressive symptoms (PHQ-9 OR 0.72 *v.* GAD-7 1.16; *P* for equal coefficients 0.013) and MMF tracked anxiety (0.68 *v.* 1.01; *P* = 0.050). E-values ranged from 1.42 for MDD (confidence-limit E-value 1.15) to 1.80 for EBF (1.45). An unmeasured confounder explaining 1.6 % of the residual variance of both PHQ-9 and MDD would move the MDD interval to include zero, against 4.8 % for EBF and 6.5 % for GAD-7–MMF. Firth-penalized estimates for the indicators with the fewest events per parameter were close to the maximum-likelihood ones (EBF 0.66, with 17.2 events per parameter; CBF 0.90, with 5.2; Supplementary Table S17). Of the 130 children aged 12–23 months who were not breastfed, 25 had never been breastfed and 105 had stopped.

Post hoc checks on the PHQ-9–MDD association (Supplementary Section S4.1) found maternal education to be a negative confounder: the association strengthened once education entered the model (2.16 to 3.69 pp). The common OR across cut-offs 1–6 (1.08; 95 % CI 0.93, 1.24) was compatible with no association, so the data do not distinguish a small shift in the food-group count from a threshold-specific or chance finding. In a specification curve, all 216 specifications were positive (102 with intervals excluding zero; joint *P* = 0.0033), which argues against chance agreement but cannot exclude a reporting artefact shared by every specification. DML agreed with the survey regression (3.8 pp; 95 % CI 0.6, 7.0), as expected when the covariates hardly predict PHQ-9 (held-out *R*^2^ at most 0.010). PHQ-9 had little spatial structure (7.0 % of its variance between districts), the BYM2 OR for MDD was 1.23 (95 % credible interval 1.06, 1.42), and no PHQ-9 × food-insecurity interaction was found (Supplementary Section S4.2).

## Discussion

In this nationally representative survey, maternal symptoms were associated with how young children were fed, though not always in the expected direction. Higher depressive symptoms went with less EBF, and both scores with more sweet drinks; neither association changed significantly within clusters or interviewers. Higher depressive symptoms also went with fewer children eating no vegetable or fruit, opposite to our hypothesis; this association was stable through rung 3 and persisted under every proxy. Most of the anxiety–meal-frequency association disappeared within clusters and interviewers, a pattern that is compatible with community and interviewer sources if the assumptions of the ladder hold, although neither step alone was significant after adjustment for multiple comparisons; interviewers accounted for 13.3–14.2 % of the within-cluster variance in symptom scores. The positive association with dietary diversity is unresolved: its fall at rung 4 came mainly from sweet-drink reports.

### Caregiving and food access

The EBF association fits the caregiving pathway and agrees with the literature on perinatal depression and breastfeeding^(5–7)^ and with a multi-country DHS analysis in which breastfeeding was inversely associated with depressive symptoms, most consistently in Bangladesh^(19)^. A single interview cannot tell whether symptoms shorten exclusive breastfeeding or breastfeeding difficulties raise symptoms, and both directions have support^(6)^, so our EBF result describes the BDHS 2022 population rather than estimating a causal effect. EBF is also the indicator most exposed to a reporting tendency, because any endorsed item ends it, and it has no fourth rung; the two proxies from outside the recall list left it unchanged, but neither is a strong measure of reporting. The food-access indicators (EFF, MAD) showed no association, and the symptom associations did not vary with district food-insecurity vulnerability, which gives no support to food access as the link in these data.

### The associations opposite to the hypothesis

Higher dietary diversity and fewer children eating no vegetable or fruit with higher PHQ-9 scores run opposite to our hypothesis and to most studies, except one in the eastern Democratic Republic of Congo^(14)^, where the children were older and the instruments differed (Supplementary Table S25). We considered three explanations. The first is reporting: a mother who endorses more symptom items also endorses more food items, a form of common-method variance^(27)^. The data support a narrower version: over-endorsement lay mainly in sweet drinks, and mainly those items made the MDD association fall at rung 4. The BDHS cannot separate two readings of this. If sweet-drink reports are partly reporting style, the fall is a reporting signature, and the sweet-beverage association is then also suspect. If they reflect real feeding, adjusting for them removes real variation, as the simulation shows for a proxy that counts real feeding, and part of the MDD association is real and tied to sweet drinks, which may be given to soothe a child and are common among young children in Bangladesh^(21)^. The ZVF association does not depend on this choice: it held under every proxy, although the uniform benchmark would attribute up to 43 % of it to over-reporting. The second explanation is chance after the emphasis given to MDD, the focus of an earlier version of this analysis (*q* = 0.052 among 22 tests). The third is unmeasured household conditions, but the two we can name (food insecurity, low caregiver support) would raise symptoms and lower dietary diversity^(8,9)^, biasing the association downward.

### Implications for nutrition research with DHS mental-health data

Interviewer effects of this size echo those reported for sensitive DHS items^(26)^, a recognized threat to face-to-face measures^(23)^. They are notable here because, for standard DHS items, the 2017–18 Bangladesh DHS had among the lowest median interviewer correlations^(25)^, and because the observed characteristics of the women each interviewer saw do not explain them (at most 0.7 points of excess variance for characteristics the interview cannot change, against 12.9 for PHQ-9). Features of the new module could contribute, including the pictorial response aid, differences between experienced and new interviewers, and the referral offered at a score of 10, which might give interviewers a reason to record lower scores; these are hypotheses. Their consequence may be visible in the meal-frequency result, where both associations moved towards zero within interviewers, but the evidence for these steps is weaker after adjustment for multiple comparisons (*q* = 0.060 for GAD-7 and 0.060 for PHQ-9). Nutrition analyses that link DHS mental-health scores to mother-reported feeding should report interviewer variance and the full ladder alongside the pooled estimate, and survey programmes could monitor the module at interviewer level during fieldwork. For programmes, the EBF finding suggests that maternal mental health is relevant to breastfeeding support, although a cross-sectional association does not show that treating symptoms would change feeding.

### Strengths and limitations

The study used a nationally representative sample, validated screening scales, all eleven 2021 indicators in one multiplicity family and a coding of the indicators that reproduced the survey report. The design ladder needs only interviewer identifiers and the recall list, which every DHS releases. With several artefacts present no rung is unbiased (Fig. 1), and signatures should be read from intervals for the changes between rungs, not from point estimates. In the simulation, rung 4 removed a share of the reporting bias close to the proxy’s unknown reliability, and a proxy that also counts real feeding removed part of a true effect, so rung 4 is informative only with a check of what the proxy counts. Within-interviewer comparisons rest on few informative units, which widens intervals, as for EBF. Its readings rest on the assumptions set out in the Experimental methods: interviewers were not randomly assigned within clusters, and the balance check found departures that were detectable but small; the proxy may count some real feeding; and a change between rungs 1 and 2 cannot distinguish community confounding from a genuine difference between the between- and within-cluster associations. The ladder does nothing about reverse causation or confounders that vary within cluster and interviewer, such as household food insecurity. The design is cross-sectional: symptoms refer to 2 weeks and feeding to one day. The PHQ-9 and GAD-7 are screening tools, administered here with a pictorial aid whose labels differ from the original anchors and validated in Bangla among university students, and only 104 mothers scored 10 or more. Restricting the sample to currently married mothers excluded only 23 children in the main sample but limits generalization. The checks on the PHQ-9–MDD association were post hoc, and the changes between rungs were adjusted for multiplicity across the eight bootstrapped associations only, not all 22 pairs. The strongest remedy is an independent, pre-specified test in other DHS surveys that carry the depression module, such as those analysed by Khalid *et al.*^(19)^.

## Conclusions

In Bangladesh, higher maternal depressive symptoms were associated with less exclusive breastfeeding and with fewer children eating no vegetable or fruit, and both depressive and anxiety symptoms with more sweet drinks; none of these associations changed significantly within communities and interviewers. Most of an anxiety–meal-frequency association disappeared within clusters and interviewers, although neither step alone was significant after adjustment for multiple comparisons. A depressive symptom–dietary diversity association, opposite to our hypothesis and examined post hoc, remains unresolved: its fall with the reporting proxy came mainly from sweet-drink reports, which may reflect reporting or real feeding, a question that also bears on the sweet-drink association itself. Interviewers accounted for about one-seventh of the within-cluster variance in recorded symptoms (13.3–14.2 %), not explained by the observed characteristics of the women they interviewed. Whenever one respondent reports both exposure and outcome, pooled estimates from DHS mental-health data should be accompanied by within-cluster and within-interviewer estimates, a checked reporting proxy and a statement of the assumptions under which changes between them can be read.

## Supporting information

Supplementary material (version 2)

## Acknowledgements

The authors thank the DHS Program for access to the BDHS 2022 data, and Sorful Alam Akib for reading and commenting on the manuscript.

During the preparation of this work the authors used ChatGPT (OpenAI) and Claude (Anthropic) in order to draft and edit text, search for and check literature, and write and check the analysis and plotting code. After using these tools, the authors reviewed and edited the content as needed and take full responsibility for the content of the published article. The versions used were GPT-6.2 Sol (ChatGPT) and Claude Opus 5.5 and 5.6 (Claude).

## Authorship

M.F.A. conceived and designed the study, obtained and processed the data, carried out the analysis and wrote the first draft. N.A.U. contributed to the conception of the study and to the data processing. H.M.R. guided the methodology, in particular the inclusion of the spatial model, and reviewed the manuscript with critical feedback. All authors read and approved the final manuscript.

## Data availability statement

The BDHS 2022 data are available from the DHS Program (https://dhsprogram.com) to registered users whose research project is approved; the displaced cluster coordinates require a separate request. Under the DHS terms of use the survey files cannot be redistributed by the authors. District boundaries are from GADM^(52)^ and the district vulnerability index from IFPRI^(50)^. The code that rebuilds every estimate, table and figure from the raw survey files, together with the non-restricted inputs, is available on GitHub (https://github.com/mdfoysalahmed1086-hue/BDHS2022_JNS_code; version 1.1.0) and archived at Zenodo (https://doi.org/10.5281/zenodo.25701086), and from the corresponding author on request.

## Abbreviations

BDHS: Bangladesh Demographic and Health Survey
BoF: bottle feeding
BYM2: Besag–York–Mollié model (reparameterized)
CBF: continued breastfeeding
DHS: Demographic and Health Surveys
DML: double/debiased machine learning
EBF: exclusive breastfeeding
EFF: egg and/or flesh food
GAD-7: Generalized Anxiety Disorder-7
IYCF: infant and young child feeding
MAD: minimum acceptable diet
MDD: minimum dietary diversity
MixMF: mixed milk feeding
MMF: minimum meal frequency
OR: odds ratio
PHQ-9: Patient Health Questionnaire-9
pp: percentage points
SwB: sweet beverage consumption
UFC: unhealthy food consumption
ZVF: zero vegetable or fruit consumption

