## Supplementary material (version 2) for "Maternal depressive and anxiety symptoms and infant and young child feeding in Bangladesh: assessing community, interviewer and reporting explanations in the 2022 Demographic and Health Survey"

Preprint, version 2 (December 2026). Tables and figures numbered without the prefix S refer to the main manuscript.

**S5 Supplementary results** **7**

**S6 Comparison with earlier studies** **20**

### S1 Analysis map

**Table S1:** Every analysis in the paper: its purpose, specification and where it is reported. “Primary covariates” are listed in the main text (Experimental methods); all regressions are design-based unless stated otherwise.

| Analysis | Purpose | Specification | Reported in |
|---|---|---|---|
| Indicator panel | Primary analysis: all eleven indicators against both scores | 22 logistic models; OR and standardized pp per 5 points; one Benjamini–Hochberg family | Table 2 (main text), Table S5 |
| Design ladder | Separate community, interviewer and reporting sources | Linear probability models: pooled; cluster FE; cluster + interviewer FE; + reporting-volume proxy; changes between rungs from 20,000 Rao–Wu bootstrap replicates | Fig. 2 (main text), Tables S7, S8 |
| Calibrated simulation | Derive and check each artefact’s signature on the ladder; sensitivity to its assumptions | 1,000 synthetic surveys per scenario with the BDHS fieldwork structure; grids over proxy reliability, artefact strength, a proxy that counts real feeding and non-random assignment | Fig. 1 (main text), Tables S23, S24, Section S3.3 |
| Interviewer variance and assignment | Size of interviewer effects in the mental-health module; whether assignment to interviewers was arbitrary | Cluster FE *vs* cluster + interviewer FE, 19,930 women; the same for characteristics the interview cannot change, against a permutation null | main text (Results), Fig. 3 (main text)a, Table S14 |
| Recall items | Test for a shared tendency to endorse items, and where it lies | 25 item-level logistic models, with and without interview month; total items and item sets (Poisson) | Fig. 3 (main text)b, Tables S10, S11 |
| Reporting proxies and benchmark | Size of a possible reporting contribution, and what the proxy counts | Rung 4 with the original proxy, with proxies without sweet drinks and with two proxies outside the recall list; Poisson benchmark | Tables S12, S13, Section S3.4 |
| Pre-exposure outcomes | Negative controls for reporting and confounding | Birth-related outcomes, 0–23 months | Table S16 |
| Within–between and conditional logit | Community components of each score | Mundlak split at cluster and district level; unweighted conditional logit | Table S9 |
| Covariate sensitivity, joint scores, E-values, robustness values | Sensitivity to adjustment and to unmeasured confounding | Extended covariates; child illness; alternative coding; both scores together; VanderWeele and Ding [1]; Cinelli and Hazlett [2] | Table S15 |
| Binary cut-offs, raw contrasts | Scale of the exposure | PHQ-9 $\geq 5$, $\geq 10$, GAD-7 $\geq 10$; 0 *vs* 5 and 5 *vs* 10 points | Tables S6, S20 |
| Firth models | Sparse-data bias | Jeffreys-penalized logistic regression | Table S17 |
| PHQ-9–MDD checks (post hoc) | Adjustment pattern, breastfeeding, age, count, chance | Sequential and leave-one-out LPM; by breastfeeding status; age interaction; count cut-offs and stacked model; specification curve with joint inference; DML | Section S4.1; Tables S18, S19; Fig. S2; Section S3.5 |
| Spatial models | Whether district structure confounds the score | BYM2 + cluster effect (two graphs, two priors, weighted); Spatial+; district Mundlak; IFPRI interaction and correlations across draws | Section S4.2; Tables S21, S22; Fig. S3 |
| Ridge comparison | What prediction models can say about an exposure | Ridge with no, penalized and unpenalized PHQ-9; PSU bootstrap | Section S4.3, Table S4 |

### S2 Samples, indicators and characteristics

Table S2 gives the sample flow, Table S3 the validation of the indicator coding against the survey report and Table 1 (main text) the main sample’s characteristics by PHQ-9 band. The indicators follow the 2021 definitions [3] with DHS-8 conventions [4]: “don’t know” was counted as consumed for EBF and zero vegetable or fruit; egg and/or flesh food includes processed meat; and milk feeds sum animal milk, formula and yogurt. From the design-based standard errors, the minimum detectable OR per 5 points with 80% power and two-sided $\alpha = 0.05$ was 1.22–1.29 for the indicators at 6–23 months and 1.41–1.67 among infants. The study was therefore powered for moderate associations per severity band but not for small associations among infants.

**Table S2:** Sample flow. The starting file contains all 8,784 children under 5 years in the BDHS 2022 children’s recode (KR) file whose mothers completed the long women’s questionnaire; 8,508 were alive. All exclusions at the covariate step were children whose mothers were not currently married (partner characteristics are covariates); no currently married mother had a missing covariate. The analysis is complete-case.

| Step | 0–5 m | 6–23 m | 12–23 m | 0–23 m |
|---|---:|---:|---:|---:|
| Living children | 8,508 | 8,508 | 8,508 | 8,508 |
| In the age range | 915 | 2,619 | 1,636 | 3,534 |
| Youngest child living with mother (IYCF module) | 905 | 2,552 | 1,584 | 3,457 |
| Both symptom scores complete | 902 | 2,543 | 1,576 | 3,445 |
| Mother currently married (all covariates then complete) | 901 | 2,520 | 1,557 | 3,421 |
| Partner’s education known (analysed) | 899 | 2,516 | 1,554 | 3,415 |
| Clusters | 487 | 661 | 611 | 668 |

**Table S3:** Validation of the indicator coding against the BDHS 2022 final report (all eligible children, before the analytic exclusions; survey-weighted %).

| Indicator | $n$ | Rebuilt (%) | Report (%) | Difference (pp) |
|---|---:|---:|---:|---:|
| Minimum dietary diversity | 2,552 | 37.55 | 37.6 | −0.05 |
| Minimum meal frequency | 2,552 | 65.36 | 65.3 | 0.06 |
| Minimum acceptable diet | 2,552 | 29.67 | 29.6 | 0.07 |
| Egg and/or flesh food | 2,552 | 62.06 | 62.1 | −0.04 |
| Sweet beverage | 2,552 | 31.51 | 31.5 | 0.01 |
| Unhealthy food | 2,552 | 49.42 | 49.4 | 0.02 |
| Zero vegetable or fruit | 2,552 | 45.93 | 45.9 | 0.03 |
| Milk feeding frequency (non-breastfed) | 173 | 51.13 | 51.1 | 0.03 |
| Exclusive breastfeeding, 0–5 m | 905 | 53.11 | 53.4 | −0.29 |
| Mixed milk feeding, 0–5 m | 905 | 21.76 | 21.8 | −0.04 |
| Introduction of solid foods, 6–8 m | 475 | 76.89 | 75.9 | 0.99 |
| Continued breastfeeding, 12–23 m | 1,636 | 88.28 | 88.3 | −0.02 |
| Bottle feeding, 0–23 m | 3,457 | 21.81 | 22.2 | −0.39 |

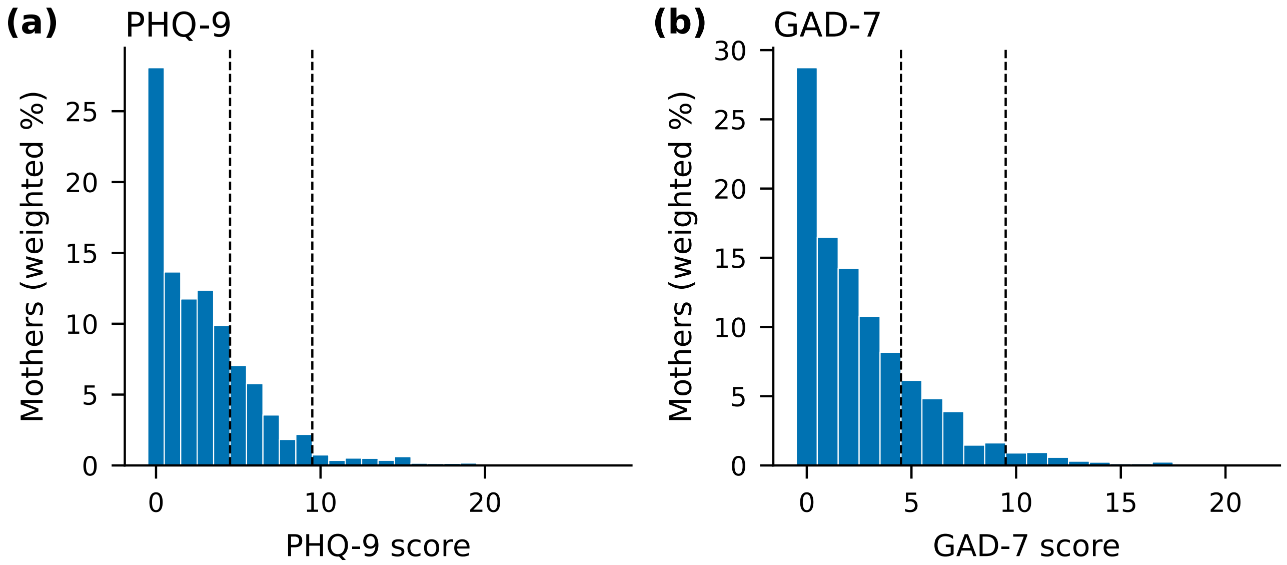

**Figure S1:** Distribution of (a) PHQ-9 and (b) GAD-7 scores among mothers of children aged 6–23 months (survey-weighted). Dashed lines mark the cut-offs of 5 and 10.

### S3 Methods details

#### S3.1 Estimators and intervals

Each primary model is a logistic regression $\operatorname{logit}\Pr(y_i = 1) = \alpha + \beta z_i + x_i^\top \gamma$ with $z_i$ the score divided by 5, fitted by survey-weighted pseudo-likelihood. Variances are Taylor-linearized over strata and clusters on the full design [5]. The standardized difference is

$$\Delta = \frac{\sum_i w_i \{\operatorname{expit}(\hat{\eta}_i + \hat{\beta}) - \operatorname{expit}(\hat{\eta}_i)\}}{\sum_i w_i}, \qquad \hat{\eta}_i = \hat{\alpha} + \hat{\beta} z_i + x_i^\top \hat{\gamma}. \tag{S1}$$

Its influence function adds two parts: the effect of estimating the coefficients, $\nabla_\theta \Delta^\top A^{-1} U_i$ (with $U_i$ the weighted score contribution and $A$ the weighted information), and the effect of averaging over the sample's covariate distribution, $w_i(d_i - \Delta)/\sum_j w_j$, where $d_i$ is child $i$'s own difference. The design-based variance of the summed influence functions gives the “full linearization” interval; dropping the second part gives the conditional delta-method interval. The two differed by at most 1.002-fold here (Table S20).

#### S3.2 The design ladder

All rungs are survey-weighted linear probability models with the primary covariates. On rungs 2–4, cluster (and interviewer) fixed effects are absorbed from the outcome, the score, the covariates and the proxy by alternating weighted projections until the maximum change is below $10^{-10}$. The slope is then estimated from the residualized variables, which by the Frisch–Waugh–Lovell theorem equals the fixed-effects estimate. Variances are linearized over strata and clusters. The reporting-volume proxy is the number of recall items endorsed outside the indicator's own items. For MDD, MMF, MAD, egg and/or flesh food and zero vegetable or fruit, it counts the ten liquids and foods outside the eight MDD food groups: plain water, juice, tea or coffee, soup or clear broth, other liquids, chocolate-flavoured drinks, soda, sweets, other solid or semi-solid food, and chips or fried snacks. For sweet beverage, it counts plain water, soup or clear broth, sweets, other solid food, and chips. For unhealthy food, it counts plain water, juice, tea or coffee, soup or clear broth, other liquids, chocolate-flavoured drinks, soda and other solid food. The proxy enters as a categorical variable. The alternative proxies of Table S13 drop the five sweet or sweetenable drinks (P1), also sweets and chips (P2), or replace the recall list by the number of the five wife-beating justification items answered yes (P3) or of child illness symptoms in the previous 2 weeks (P4).

Changes between rungs are estimated by a Rao–Wu bootstrap [6]. In each of 20,000 replicates, $n_h - 1$ of the $n_h$ clusters of each stratum of the full frame are drawn with replacement, the survey weights are multiplied by $n_h/(n_h - 1)$ times the number of draws, and every rung is re-estimated with the same absorption. The 95% interval of a change is the 2.5th–97.5th percentile of its replicate values. At the observed sample the fast estimator used in the replicates reproduces the rung estimates of Table S7 to within $10^{-12}$ pp.

#### S3.3 Calibrated simulation

Each synthetic survey has the main sample's 661 clusters and their observed numbers of children. Twenty teams of five interviewers are assigned to clusters at random, one team per cluster, and each mother is interviewed by a randomly chosen member of the visiting team. With $T$ the variance of the recorded PHQ-9 in the data, true symptoms are $S_i = 3 + a_{k(i)} + e_i$, with cluster effects $a_k \sim N(0, 0.1T)$, and the recorded score is $z_i = S_i + u_{j(i)} + \lambda r_i$. The interviewer shifts $u_j$ have variance equal to the observed interviewer share of the within-cluster variance times $0.9T$, the reporting tendency is $r_i \sim N(0,1)$, and $\operatorname{var}(e_i) = 0.9T - \operatorname{var}(u) - \lambda^2$. Community feeding conditions $c_k$ and interviewer recording shifts $v_j$ are standard normal, correlated with $a_k$ (correlation $\rho_c$) and with $u_j$ ($\rho_v$). The outcome is Bernoulli with probability $p_i = P_0 + \beta(S_i - 3)/5 - g_c c_{k(i)} - g_v v_{j(i)} + g_r r_i$, truncated to $[0.01, 0.99]$, where $P_0$ is the observed MDD prevalence. The proxy is $\sqrt{0.5}\, r_i + \sqrt{0.5}\, \xi_i$ with $\xi_i \sim N(0,1)$, so its reliability is 0.5. The scenarios set: (2) $\rho_c = 0.6$, $g_c = 0.06$; (3) $\rho_v = 0.6$, $g_v = 0.06$; (4) $\lambda = 1$, $g_r = 0.04$; (5) $\beta = -0.05$; and (6) all of these. Estimators are unweighted linear probability models of $y$ on $z/5$ with cluster-robust standard errors, with fixed effects absorbed as above. A grid over $\rho_v \in \{0, 0.2, 0.4, 0.6, 0.8\}$ examined the strength of the interviewer artefact: the pooled bias reached $-2.7$ pp, while rung 3 stayed within $\pm 0.21$ pp. The simulation omits weights and covariates, so it isolates the artefacts the ladder targets. Table S24 varies the assumptions: the proxy's reliability (0.25–0.9); the artefact strengths; a proxy $\sqrt{\rho}\, r_i + \delta f_i + \sqrt{1-\rho-\delta^2}\,\xi_i$ that also loads on a standardized feeding breadth $f_i$ through which symptoms have a true effect; and assignment of mothers to the visiting team's interviewers sorted by a household factor that raises symptoms and lowers the outcome.

##### S3.4 Uniform over-reporting benchmark

For an indicator defined by the *absence* of reported items (EBF, zero vegetable or fruit), let $P$ be its prevalence. If the number of items a mother reports from the indicator's set is Poisson, its mean is $\lambda_0 = -\log P$. A 5-point higher score multiplies every item's expected count by $M$, the measured mean ratio for total items (1.06; 1.03 to 1.10), while diet is unchanged. The indicator then becomes $e^{-M\lambda_0}$, and the difference $e^{-M\lambda_0} - P$ is what over-reporting alone would produce. For indicators defined by the *presence* of items (sweet beverage, unhealthy food, egg and/or flesh food), the same calculation applies to $1-P$. The benchmark assumes that over-reporting is uniform across items and the same for mothers of infants, so it is neither an estimate nor a bound. For unhealthy food and egg and/or flesh food it predicts positive differences, whereas the observed differences were near zero or negative (Table S12), and the item sets show over-endorsement concentrated in sweet drinks (Table S11); over-reporting is therefore not uniform across items.

##### S3.5 Double/debiased machine learning

The partially linear model is $Y = \theta Z + g(X) + \varepsilon$ with $\mathrm{E}[\varepsilon \mid X, Z] = 0$, and the exposure equation is $Z = m(X) + V$ with $\mathrm{E}[V \mid X] = 0$, where $Y$ is MDD, $Z$ the PHQ-9 score and $X$ the primary covariates [7]. The nuisance functions $\ell(X) = \mathrm{E}[Y \mid X]$ and $m(X)$ were learned either by elastic net (logistic for $\ell$, linear for $m$; mixing parameter 0.5; penalty chosen by inner cross-validation grouped by cluster) or by random forests. Cross-fitting used five folds of whole clusters balanced within strata. The final stage regresses $Y - \hat{\ell}(X)$ on $Z - \hat{m}(X)$ with survey weights and a design-based standard error. The procedure was repeated over 25 fold assignments, and we report the median estimate with an interval that combines the within-split variance and the variation between splits. Because $\hat{m}(X)$ explains almost none of $Z$ (held-out $R^2$ 0.010), $Z - \hat{m}(X) \approx Z - \bar{Z}$, and DML reduces to a regression on the centred raw score. Its intervals treat the nuisance predictions as fixed; a multiway cluster-robust version [8] is a natural extension.

##### S3.6 Spatial models, district graph and the IFPRI index

The BYM2 models are $\operatorname{logit}\Pr(y_i = 1) = \alpha + \beta z_i + x_i^\top \gamma + b_{d(i)} + \tau\varepsilon_{k(i)}$, with district effects $b = \sigma\{\sqrt{1-\phi}\,v + \sqrt{\phi/s}\,u\}$ [9]. Here $v \sim N(0, I)$ is the unstructured part, $u$ an intrinsic conditional autoregressive field on the district graph [10], $s$ its scaling factor (0.486 for the 4-nearest-neighbour graph), $\sigma$ the district standard deviation and $\phi$ the share of district variance that is spatially structured; $\varepsilon_k \sim N(0, 1)$ is the cluster effect with standard deviation $\tau$. The priors are a penalized-complexity-type exponential prior on $\sigma$ with $\Pr(\sigma > 1) = 0.01$, Beta(1, 1.6) on $\phi$ (Beta(1, 1) in the uniform-prior variant) and half-normal(1) on $\tau$. The weighted variant multiplies each log-likelihood term by the survey weight rescaled to average one, so that the weighted likelihood keeps the sample size. Its intervals are pseudo-posterior intervals that are not calibrated to the design. Models were sampled with the No-U-Turn sampler [11] (two chains of 1000 draws after 1500 tuning iterations). The estimated parameters are $\alpha, \beta, \gamma, \sigma, \phi, \tau$ and the latent fields, and all $\hat{R} \leq 1.016$.

The queen-contiguity graph was built from the GADM district polygons [12] and has 148 edges in one connected component; no edges were added (0). The alternative graph joins each district to its four nearest neighbours by centroid distance, symmetrized (156 edges). Spatial+ regresses the score on the first $k$ of the 63 non-constant eigenvectors of the graph Laplacian and uses the residual as the exposure [13]. It addresses confounding by an unmeasured, spatially smooth variable, the “data generation” type of spatial confounding, rather than the change in estimates that follows from adding a spatial random effect, the “analysis model” type [14]. What it can remove is bounded by the share of PHQ-9 variance between districts (one minus the ratio of the survey-weighted within-district to total sum of squares; 7.0%); $k$ = 5, 10 and 20 represent 8%, 16% and 32% of the eigenvectors. The district food-insecurity vulnerability index is the overall district score published by IFPRI [15]; higher values indicate greater vulnerability, and one of its components describes child feeding, so its correlation with district MDD is partly built in. District names were matched to the survey's district codes after harmonizing 9 spelling variants, and every district received a score; the crosswalk is in the code package. Correlations were computed for each of 2,000 posterior draws of the district effects and summarized by their median and 2.5th and 97.5th percentiles; spatial dependence means that the effective number of districts is below 64.

#### S3.7 Specification curve and joint inference

The 216 specifications cross three MDD definitions (5 of 8 groups; the historical 4 of 7; 5 of 8 with breastfeeding from the current-status question), three exposure codings (per 5 points; $\geq 5$; $\geq 10$), four adjustment sets (none; basic; primary; primary plus extended), three fixed-effect choices (none; district; cluster) and two weightings. Linear probability models give comparable slopes. Following Simonsohn et al. [16], the null was imposed in every specification by subtracting the estimated association ($y^* = y - \hat{b}_s z$). We then drew 300 Rao–Wu bootstrap samples, resampling $n_h - 1$ clusters with replacement in each stratum with multipliers $n_h/(n_h - 1)$ [6], and re-estimated every specification. The $p$-values are the shares of bootstrap draws (counting the observed sample) whose median estimate or number of significant positive estimates is at least as large as observed.

#### S3.8 Software

Python 3.13 with NumPy 2.5, pandas 3.0, SciPy 1.18, statsmodels 0.15, scikit-learn 1.9, PyMC 6.4 [11], ArviZ 1.3, GeoPandas 1.2 and Matplotlib 3.11. Seeds are fixed in the code, and the notebooks run in sequence (`run_all.py`).

### S4 Further results

#### S4.1 Post hoc checks on the PHQ-9–MDD association

The post hoc checks on the PHQ-9–MDD association (Tables S18 and S19) explain its adjustment pattern and its relation to the food-group count. On the linear-probability scale it was 3.28 pp (−0.03 to 6.59) without covariates, 2.16 pp after basic demographics and 3.69 pp once maternal education entered; religion added little (3.79 pp). Maternal education is a negative confounder: mothers with more education had lower PHQ-9 scores (mean 2.37 with higher education *vs* 3.49 with none), and their children were more likely to meet MDD (53.5% *vs* 21.8%). The number of food groups rose by 0.07 groups per 5 points (−0.05 to 0.20), the same direction. Of the 546 children with exactly three groups, 513 were breastfed and so one group short of MDD. The share of children in that position was 21.7%, 20.0%, 22.2% and 12.3% across PHQ-9 scores of 0, 1–4, 5–9 and 10 or more. A stacked model did not reject equal slopes across cut-offs 1–6 ($F(5, 611) = 1.64$; $p = 0.148$), but its common OR (1.08; 0.93 to 1.24) is also compatible with no association, so the data do not distinguish a small shift in the count from a threshold-specific or chance finding. The seven-group cut-off rests on 35 events and 166 boundary predictions and is unreliable. The association did not differ by child age ($F = 0.07$; $p = 0.933$). In the specification curve, all 216 specifications were positive (median 3.9 pp for the 72 per-5-point specifications), and 102 had intervals excluding zero, against a median of 0 and a 95th percentile of 8 under the null (joint $p = 0.0033$, the smallest value attainable with 300 draws; $p = 0.027$ for the median estimate). DML gave 3.8 pp (0.6 to 7.0) per 5 points. However, the covariates hardly predict PHQ-9 (held-out $R^2$ 0.001 for least squares, 0.010 for elastic net and 0.001 for random forests; in-sample least squares 0.029). The residualized score is therefore essentially the raw score, and agreement between DML and the survey regression is expected rather than confirmatory. Similarly, the joint inference argues against chance agreement among the specifications, but it cannot separate a true association from a reporting artefact that every specification shares. The ladder examines that question, under the assumptions stated in the main text (Experimental methods).

#### S4.2 Geography

PHQ-9 had little spatial structure: 7.0% of its variance lay between districts, and Spatial+ filtering with up to 20 of the 63 district eigenvectors (32%) removed at most 1.91% of it. Spatial+ targets confounding by an unmeasured, spatially smooth variable (the “data generation” type of spatial confounding in the terms of Khan and Berrett [14]), so it had little to remove here (Table S21). The PHQ-9–MDD OR was 1.23 (95% credible interval 1.06 to 1.42) in a BYM2 model with a cluster effect and 1.23 (1.07 to 1.42) on the 4-nearest-neighbour graph. The spatial mixing parameter was poorly identified (posterior median 0.60; 0.09 to 0.96). Within districts the MDD OR was 1.25 (1.06 to 1.46) and between districts 0.74 (0.40 to 1.40). No PHQ-9 $\times$ food-insecurity interaction was detected (smallest $p = 0.307$). District residual MDD correlated with the IFPRI vulnerability index (posterior median $r = -0.32$; $-0.54$ to $-0.04$), a correlation that is partly built in because the index includes a child-feeding component (Table S22). Small-area estimates of district MDD ranged from 26.3% to 53.0% (Figure S3).

#### S4.3 Prediction is not estimation

Ridge models show why predictive accuracy cannot validate an exposure contrast (Table S4). Adding PHQ-9 did not improve held-out prediction of MDD (log-loss difference $-0.0004$; 95% interval $-0.0035$ to 0.0047), and every ridge model improved on a no-information model by only about 5.5% (log loss 0.6250 *vs* 0.6616). Yet models with indistinguishable loss gave different PHQ-9 contrasts: 2.50 pp (0.83 to 4.25) when the PHQ-9 coefficient was penalized and 4.14 pp (1.38 to 7.30) when it was not, a difference of 1.63 pp (0.56 to 3.03). The unpenalized design-based logistic model with the same covariates gave 4.78 pp (with the primary covariates of Table 2 (main text), 3.8 pp). Penalizing the exposure shrinks its contrast toward zero without changing predictive accuracy, and penalizing only the covariates can bias it as well [17]. Analysts who read exposure contrasts from penalized or machine-learning prediction models should leave the exposure unpenalized and treat the contrast as an estimate that needs its own justification and its own uncertainty.

**Table S4:** Prediction is not estimation: ridge logistic models for MDD with the primary covariates, residence, interview period and district indicators. Held-out survey-weighted log loss and Brier score (lower is better) from five folds of whole clusters balanced within strata, with the penalty tuned by inner cross-validation in each training fold. Contrast: average change in predicted MDD prevalence (pp) when every held-out child’s maternal PHQ-9 is set to 5 rather than 0. “Unpenalized” rescales the PHQ-9 column so that its coefficient is effectively not shrunk. Intervals: 200 PSU bootstrap draws (whole clusters resampled within strata), each refitting every fold model at its tuned penalty. Differences from the PHQ-free model (95% interval): log loss $-0.0004$ ($-0.0035$ to 0.0047) penalized and $-0.0012$ ($-0.0064$ to 0.0024) unpenalized; Brier $-0.0004$ ($-0.0018$ to 0.0014) and $-0.0005$ ($-0.0029$ to 0.0010). Unpenalized minus penalized contrast: 1.63 (0.56 to 3.03) pp.

| Model | Log loss | Brier | Contrast, pp (95% interval) |
| --- | ---: | ---: | --- |
| No-information (weighted prevalence) | 0.6616 | 0.2344 | – |
| Ridge, no PHQ | 0.6262 | 0.2178 | – |
| Ridge, PHQ penalized | 0.6259 | 0.2174 | 2.50 (0.83 to 4.25) |
| Ridge, PHQ unpenalized | 0.6250 | 0.2173 | 4.14 (1.38 to 7.30) |
| Design-based logistic, same covariates, unpenalized (in-sample reference) | – | – | 4.78 |

### S5 Supplementary results

**Table S5:** Standardized differences for Table 2 (main text) with 95% CIs and unadjusted $p$-values. Events, children meeting the indicator.

| | | PHQ-9, per 5 points | | GAD-7, per 5 points | |
|---|---|---|---|---|---|
| Indicator | Events | pp (95% CI) | $p$ | pp (95% CI) | $p$ |
| Exclusive breastfeeding | 469 | −8.6 (−13.2 to −4.1) | <0.001 | −5.3 (−11.8 to 1.1) | 0.104 |
| Mixed milk feeding | 185 | 1.4 (−3.7 to 6.5) | 0.578 | 0.7 (−5.1 to 6.5) | 0.806 |
| Continued breastfeeding | 1,424 | −0.8 (−3.0 to 1.3) | 0.427 | 0.5 (−1.7 to 2.8) | 0.660 |
| Minimum dietary diversity | 957 | 3.8 (0.7 to 7.0) | 0.017 | 2.6 (−0.9 to 6.1) | 0.138 |
| Minimum meal frequency | 1,650 | −5.3 (−8.9 to −1.7) | 0.003 | −8.5 (−12.4 to −4.6) | <0.001 |
| Minimum acceptable diet | 757 | −0.9 (−3.9 to 2.2) | 0.572 | −1.0 (−4.2 to 2.2) | 0.555 |
| Egg and/or flesh food | 1,552 | −1.1 (−4.3 to 2.0) | 0.477 | −1.3 (−4.9 to 2.4) | 0.494 |
| Sweet beverage | 800 | 4.8 (1.9 to 7.8) | 0.001 | 5.4 (1.8 to 8.9) | 0.002 |
| Unhealthy food | 1,248 | 0.6 (−2.7 to 3.8) | 0.738 | −1.5 (−5.0 to 1.9) | 0.377 |
| Zero vegetable or fruit | 1,128 | −5.1 (−8.2 to −2.0) | 0.001 | −2.2 (−5.6 to 1.1) | 0.194 |
| Bottle feeding | 713 | 1.4 (−1.1 to 3.8) | 0.268 | 1.0 (−1.7 to 3.8) | 0.463 |

**Table S6:** Binary symptom cut-offs, OR (95% CI) against mothers below the cut-off, primary covariates. Mothers at or above the cut-offs (PHQ-9 $\geq$5, PHQ-9 $\geq$10, GAD-7 $\geq$10), by analysis sample: 6–23 months, 622, 104, 92; 0–5 months, 213, 26, 18; 12–23 months, 384, 71, 61; 0–23 months, 835, 130, 110.

| Indicator | PHQ-9 $\geq$5 | PHQ-9 $\geq$10 | GAD-7 $\geq$10 |
|---|---|---|---|
| Exclusive breastfeeding | 0.70 (0.50 to 0.98) | 0.27 (0.11 to 0.68) | 0.39 (0.13 to 1.18) |
| Mixed milk feeding | 0.99 (0.64 to 1.51) | 1.77 (0.61 to 5.10) | 1.36 (0.53 to 3.48) |
| Continued breastfeeding | 0.71 (0.45 to 1.10) | 1.35 (0.51 to 3.57) | 3.30 (1.02 to 10.66) |
| Minimum dietary diversity | 1.12 (0.90 to 1.39) | 1.90 (1.14 to 3.18) | 1.23 (0.74 to 2.05) |
| Minimum meal frequency | 0.61 (0.49 to 0.78) | 0.71 (0.45 to 1.13) | 0.84 (0.53 to 1.33) |
| Minimum acceptable diet | 0.77 (0.60 to 0.99) | 1.12 (0.64 to 1.96) | 0.95 (0.54 to 1.68) |
| Egg and/or flesh food | 0.94 (0.75 to 1.17) | 0.73 (0.42 to 1.26) | 0.88 (0.50 to 1.55) |
| Sweet beverage | 1.45 (1.14 to 1.84) | 1.79 (1.14 to 2.83) | 1.99 (1.21 to 3.27) |
| Unhealthy food | 0.99 (0.80 to 1.23) | 1.02 (0.63 to 1.64) | 1.21 (0.76 to 1.92) |
| Zero vegetable or fruit | 0.77 (0.62 to 0.96) | 0.41 (0.25 to 0.66) | 0.71 (0.46 to 1.08) |
| Bottle feeding | 1.11 (0.88 to 1.41) | 1.01 (0.66 to 1.56) | 1.01 (0.59 to 1.70) |

**Table S7:** The design ladder: survey-weighted linear probability models, percentage points per 5-point higher score (95% CI). Rung 1, pooled; rung 2, cluster fixed effects; rung 3, cluster and interviewer fixed effects (absorbed by alternating projections); rung 4, rung 3 plus the reporting-volume proxy (number of recall items endorsed outside the eight MDD food groups, less any that define the indicator; Section S3.2; indicators at 6–23 months only). All rungs adjust for the primary covariates and use design-based standard errors.

| Indicator | Score | 1. Pooled | 2. Within cluster | 3. + Interviewer FE | 4. + Reporting proxy |
|---|---|---|---|---|---|
| Exclusive breastfeeding | PHQ-9 | −8.6 (−13.2 to −4.1) | −11.5 (−18.6 to −4.3) | −8.4 (−17.5 to 0.7) | – |
| | GAD-7 | −5.3 (−11.7 to 1.2) | −7.1 (−17.2 to 3.1) | −6.1 (−16.3 to 4.2) | – |
| Mixed milk feeding | PHQ-9 | 1.6 (−3.2 to 6.3) | 3.5 (−4.5 to 11.5) | 5.0 (−5.0 to 15.0) | – |
| | GAD-7 | 0.6 (−4.9 to 6.1) | −1.2 (−10.8 to 8.4) | 0.7 (−9.6 to 11.0) | – |
| Continued breastfeeding | PHQ-9 | −0.9 (−3.1 to 1.3) | 0.2 (−3.6 to 4.0) | −1.1 (−5.5 to 3.3) | – |
| | GAD-7 | 0.4 (−1.9 to 2.8) | 2.4 (−1.5 to 6.3) | 0.5 (−3.8 to 4.9) | – |
| Minimum dietary diversity | PHQ-9 | 3.9 (0.7 to 7.1) | 4.2 (0.7 to 7.6) | 4.8 (1.1 to 8.5) | 3.3 (−0.3 to 6.9) |
| | GAD-7 | 2.6 (−0.8 to 6.0) | 2.6 (−1.2 to 6.3) | 2.3 (−1.6 to 6.1) | 1.1 (−2.6 to 4.9) |
| Minimum meal frequency | PHQ-9 | −5.3 (−8.9 to −1.8) | −3.1 (−7.1 to 0.9) | 0.2 (−3.9 to 4.3) | −1.6 (−5.7 to 2.5) |
| | GAD-7 | −8.4 (−12.3 to −4.6) | −5.6 (−9.9 to −1.3) | −1.9 (−6.3 to 2.5) | −3.4 (−7.7 to 0.9) |
| Minimum acceptable diet | PHQ-9 | −0.9 (−3.9 to 2.2) | 0.5 (−2.8 to 3.8) | 2.2 (−1.2 to 5.7) | 0.8 (−2.6 to 4.2) |
| | GAD-7 | −1.0 (−4.2 to 2.3) | 0.6 (−3.0 to 4.2) | 2.1 (−1.7 to 6.0) | 1.1 (−2.6 to 4.8) |
| Egg and/or flesh food | PHQ-9 | −1.2 (−4.4 to 2.0) | −1.5 (−5.1 to 2.2) | −2.3 (−6.2 to 1.7) | −3.5 (−7.4 to 0.4) |
| | GAD-7 | −1.3 (−4.9 to 2.2) | −1.2 (−5.3 to 3.0) | −1.8 (−6.2 to 2.6) | −2.7 (−7.0 to 1.5) |
| Sweet beverage | PHQ-9 | 4.9 (1.9 to 7.9) | 4.7 (1.1 to 8.2) | 6.0 (2.1 to 9.9) | 5.7 (1.9 to 9.6) |
| | GAD-7 | 5.4 (1.9 to 8.9) | 4.0 (0.0 to 8.0) | 4.8 (0.7 to 8.9) | 4.7 (0.6 to 8.8) |
| Unhealthy food | PHQ-9 | 0.5 (−2.7 to 3.8) | 0.3 (−3.8 to 4.4) | 2.8 (−1.2 to 6.9) | 2.1 (−2.0 to 6.2) |
| | GAD-7 | −1.6 (−5.0 to 1.9) | −1.5 (−5.6 to 2.7) | 1.4 (−2.7 to 5.5) | 0.9 (−3.3 to 5.0) |
| Zero vegetable or fruit | PHQ-9 | −5.1 (−8.1 to −2.0) | −5.3 (−9.1 to −1.6) | −5.9 (−9.9 to −1.9) | −4.4 (−8.3 to −0.5) |
| | GAD-7 | −2.2 (−5.5 to 1.1) | −1.8 (−5.8 to 2.2) | −0.5 (−4.5 to 3.5) | 0.7 (−3.3 to 4.7) |
| Bottle feeding | PHQ-9 | 1.4 (−1.0 to 3.8) | 1.6 (−1.1 to 4.2) | 2.1 (−0.6 to 4.8) | – |
| | GAD-7 | 1.1 (−1.6 to 3.7) | 0.9 (−2.1 to 3.9) | 1.4 (−1.8 to 4.6) | – |

**Table S8:** Differences between rungs of the design ladder (pp per 5 points; 95% bootstrap interval) for the associations discussed in the text. Every rung is re-estimated in each of 20,000 Rao–Wu bootstrap replicates (whole clusters resampled within the 16 strata of the full frame), so the intervals account for the rungs sharing one sample. Rung estimates are in Table S7. †Interval excludes zero. After Benjamini–Hochberg adjustment of the bootstrap $p$-values across the 23 changes in the first three columns, only the proxy steps of the PHQ-9–MMF and PHQ-9–ZVF associations have $q < 0.05$ ($q = 0.040$ for both); the interviewer steps of both MMF associations have $q = 0.060$ and the GAD-7–MMF community step $q = 0.077$; the totals in the last column are not in that family. Rung 4 is defined only at 6–23 months, so EBF has no proxy column.

| Indicator | Score | Community<br>rung 2 − 1 | Interviewer<br>rung 3 − 2 | Proxy<br>rung 4 − 3 | Total to rung 3<br>rung 3 − 1 |
|---|---|---|---|---|---|
| EBF | PHQ-9 | −2.8 (−9.5 to 3.7) | 3.0 (−6.7 to 11.9) | – | 0.2 (−12.0 to 11.3) |
| MMF | GAD-7 | 2.8 (0.3 to 5.4)† | 3.7 (0.9 to 6.3)† | −1.5 (−2.7 to −0.2)† | 6.6 (3.0 to 9.9)† |
| MMF | PHQ-9 | 2.3 (−0.2 to 4.7) | 3.3 (0.6 to 5.9)† | −1.8 (−2.9 to −0.6)† | 5.5 (2.2 to 8.9)† |
| SwB | PHQ-9 | −0.2 (−2.4 to 1.8) | 1.3 (−1.2 to 3.9) | −0.2 (−0.8 to 0.3) | 1.1 (−2.1 to 4.3) |
| SwB | GAD-7 | −1.4 (−3.7 to 1.0) | 0.8 (−2.0 to 3.4) | −0.1 (−0.7 to 0.4) | −0.6 (−4.0 to 2.7) |
| ZVF | PHQ-9 | −0.3 (−2.7 to 2.2) | −0.6 (−3.2 to 1.9) | 1.5 (0.5 to 2.6)† | −0.9 (−4.2 to 2.3) |
| MDD | PHQ-9 | 0.3 (−2.1 to 2.7) | 0.6 (−1.8 to 2.8) | −1.5 (−2.6 to −0.4)† | 0.9 (−2.3 to 4.0) |
| EFF | PHQ-9 | −0.2 (−2.6 to 2.3) | −0.8 (−3.2 to 1.5) | −1.2 (−2.3 to −0.2)† | −1.0 (−4.3 to 2.2) |

**Table S9:** Within- and between-area components (Mundlak decomposition) and unweighted conditional (within-cluster) logistic regression; OR per 5 points. Cluster components split each score into the deviation from, and the leave-one-out mean of, all interviewed women in the cluster (about 30 per cluster); district components use the district mean of the analytic sample.

| | | Cluster | | District | | |
|---|---|---|---|---|---|---|
| Indicator | Score | Within | Between | Within | Between | Conditional logit |
| Exclusive breastfeeding | PHQ-9 | 0.65 (0.51 to 0.83) | 0.62 (0.32 to 1.18) | 0.64 (0.48 to 0.84) | 0.68 (0.35 to 1.32) | 0.48 (0.29 to 0.81) |
| Minimum dietary diversity | PHQ-9 | 1.25 (1.07 to 1.46) | 0.94 (0.62 to 1.43) | 1.25 (1.06 to 1.46) | 0.74 (0.40 to 1.40) | 1.24 (1.04 to 1.47) |
| Minimum meal frequency | PHQ-9 | 0.85 (0.73 to 1.00) | 0.48 (0.32 to 0.72) | 0.83 (0.71 to 0.97) | 0.39 (0.20 to 0.76) | – |
| Minimum meal frequency | GAD-7 | 0.74 (0.62 to 0.87) | 0.41 (0.27 to 0.63) | 0.71 (0.60 to 0.84) | 0.50 (0.27 to 0.91) | 0.78 (0.65 to 0.93) |
| Sweet beverage | PHQ-9 | 1.27 (1.09 to 1.48) | 1.24 (0.86 to 1.78) | 1.23 (1.06 to 1.42) | 1.89 (0.99 to 3.61) | 1.24 (1.05 to 1.47) |
| Zero vegetable or fruit | PHQ-9 | 0.78 (0.67 to 0.90) | 0.91 (0.65 to 1.27) | 0.77 (0.66 to 0.90) | 1.20 (0.68 to 2.11) | 0.80 (0.68 to 0.94) |

**Table S10:** PHQ-9 and each 24-hour recall item, children aged 6–23 months. OR per 5-point higher PHQ-9 score from design-based logistic regressions with the primary covariates, without and with interview month (fieldwork ran June–December 2022). $q$, Benjamini–Hochberg across the 25 items. Items endorsed for fewer than 50 children were not analysed.

| | | Primary covariates | | + interview month | |
|---|---|---|---|---|---|
| Recall item | % | OR (95% CI) | $q$ | OR (95% CI) | $q$ |
| Grains (rice, bread, noodles) | 82.1 | 0.76 (0.63 to 0.91) | 0.014 | 0.77 (0.64 to 0.92) | 0.019 |
| Plain water | 96.7 | 0.88 (0.56 to 1.39) | 0.663 | 0.87 (0.55 to 1.36) | 0.601 |
| Infant formula | 14.7 | 1.02 (0.83 to 1.24) | 0.880 | 1.00 (0.81 to 1.23) | 0.977 |
| Pulses | 27.4 | 1.02 (0.88 to 1.19) | 0.811 | 1.02 (0.87 to 1.19) | 0.836 |
| Fish | 32.6 | 1.02 (0.88 to 1.20) | 0.811 | 1.04 (0.89 to 1.21) | 0.702 |
| Sweet foods | 43.6 | 1.04 (0.90 to 1.21) | 0.663 | 1.05 (0.91 to 1.22) | 0.601 |
| Meat or poultry | 17.7 | 1.05 (0.88 to 1.26) | 0.663 | 1.06 (0.89 to 1.27) | 0.601 |
| Eggs | 36.2 | 1.06 (0.91 to 1.22) | 0.620 | 1.06 (0.91 to 1.23) | 0.601 |
| Chips or fried snacks | 20.0 | 1.06 (0.90 to 1.25) | 0.620 | 1.07 (0.90 to 1.26) | 0.601 |
| Animal milk | 20.1 | 1.06 (0.91 to 1.25) | 0.620 | 1.07 (0.91 to 1.26) | 0.601 |
| Other solid food | 14.6 | 1.08 (0.89 to 1.31) | 0.620 | 1.08 (0.89 to 1.31) | 0.601 |
| White roots and tubers | 53.5 | 1.09 (0.94 to 1.26) | 0.442 | 1.10 (0.95 to 1.27) | 0.419 |
| Other fruit | 26.2 | 1.10 (0.94 to 1.30) | 0.442 | 1.09 (0.93 to 1.29) | 0.464 |
| Tea, coffee or herbal drink | 6.7 | 1.12 (0.90 to 1.40) | 0.496 | 1.13 (0.91 to 1.41) | 0.464 |
| Vitamin-A-rich vegetables | 9.9 | 1.14 (0.91 to 1.43) | 0.442 | 1.14 (0.91 to 1.43) | 0.464 |
| Other vegetables | 13.8 | 1.16 (0.97 to 1.39) | 0.237 | 1.17 (0.98 to 1.41) | 0.197 |
| Dark green leafy vegetables | 26.5 | 1.24 (1.07 to 1.44) | 0.014 | 1.26 (1.09 to 1.46) | 0.011 |
| Cheese | 5.1 | 1.37 (1.03 to 1.82) | 0.071 | 1.38 (1.05 to 1.82) | 0.055 |
| Other liquid | 11.5 | 1.40 (1.15 to 1.71) | 0.005 | 1.43 (1.17 to 1.75) | 0.003 |
| Vitamin-A-rich fruit | 12.3 | 1.43 (1.20 to 1.70) | $<0.001$ | 1.38 (1.16 to 1.64) | 0.002 |
| Juice or juice drink | 13.9 | 1.45 (1.21 to 1.73) | $<0.001$ | 1.44 (1.21 to 1.72) | $<0.001$ |
| Chocolate-flavoured drink | 4.1 | 1.51 (1.17 to 1.96) | 0.009 | 1.49 (1.14 to 1.95) | 0.014 |
| Organ meat | 7.6 | 1.52 (1.24 to 1.85) | $<0.001$ | 1.51 (1.23 to 1.85) | $<0.001$ |
| Soda or energy drink | 2.6 | 1.58 (1.11 to 2.25) | 0.034 | 1.57 (1.10 to 2.24) | 0.041 |
| Nuts or seeds | 2.8 | 1.64 (1.11 to 2.43) | 0.034 | 1.61 (1.09 to 2.38) | 0.045 |

**Table S11:** Where symptom-related over-endorsement lies. (a) Number of recall items endorsed in each item set, children 6–23 months: mean count and mean ratio per 5-point higher score (design-based Poisson regression with the primary covariates; 95% CI). A respondent-level tendency to endorse items predicts similar ratios above 1 in every set. (b) The same ratio for each reporting proxy used in Table S13; a proxy can change the rung-3 estimate only if the score is associated with it.

| | Items | Mean | PHQ-9 ratio (95% CI) | GAD-7 ratio (95% CI) |
|---|---|---|---|---|
| *(a) Item sets* | | | | |
| Sweet or sweetenable drinks: juice, tea or coffee, other liquid, chocolate drink, soda | 5 | 0.39 | 1.32 (1.20 to 1.44) | 1.30 (1.17 to 1.45) |
| Sweets and chips or fried snacks | 2 | 0.64 | 1.03 (0.96 to 1.11) | 0.99 (0.91 to 1.07) |
| Plain water, clear broth or soup, other solid food | 3 | 1.12 | 1.01 (0.98 to 1.03) | 1.00 (0.97 to 1.03) |
| Items in the eight MDD food groups | 19 | 3.92 | 1.06 (1.02 to 1.10) | 1.03 (0.98 to 1.08) |
| All items | 29 | 6.07 | 1.06 (1.03 to 1.10) | 1.04 (1.00 to 1.08) |
| *(b) Reporting proxies* | | | | |
| P0 original proxy (outcome-specific), 6–23 months | | 2.14 | 1.07 (1.03 to 1.11) | 1.05 (1.01 to 1.10) |
| P1 without sweet or sweetenable drinks, 6–23 months | | 1.76 | 1.01 (0.98 to 1.05) | 1.00 (0.96 to 1.03) |
| P2 without sweet drinks, sweets or snacks, 6–23 months | | 1.12 | 1.01 (0.98 to 1.03) | 1.00 (0.97 to 1.03) |
| P3 wife-beating justification items answered yes, 6–23 months | | 0.25 | 1.03 (0.86 to 1.24) | 1.24 (1.02 to 1.50) |
| P4 child illness symptoms reported (2 weeks), 6–23 months | | 0.80 | 1.19 (1.12 to 1.26) | 1.20 (1.12 to 1.30) |
| P3 wife-beating justification items answered yes, 0–5 months | | 0.21 | 1.46 (1.05 to 2.03) | 1.47 (0.82 to 2.66) |
| P4 child illness symptoms reported (2 weeks), 0–5 months | | 0.52 | 1.24 (1.07 to 1.42) | 1.33 (1.13 to 1.57) |

**Table S12:** Two checks for a respondent’s tendency to endorse recall items. Columns 3–4: OR per 5 points without and with the reporting-volume proxy: the number of recall items endorsed outside the eight MDD food groups (10 of the 29 recall items; for SwB the 5 that are not sweet or sweetenable drinks, and for UFC the 8 that are not sweets or chips, so that no proxy shares items with its outcome; lists in Section S3.2). Columns 5–6: observed standardized difference (pp per 5 points) and the difference that over-reporting alone would produce if every item’s expected count rose by the measured mean ratio for total items (1.06 per 5 points; 95% CI limits of the ratio in brackets) and diet were unchanged (Section S3.4). Over-endorsement was concentrated in sweet drinks (Table S11), so these columns are a benchmark under uniform over-reporting, not a bound.

| Indicator | Score | OR, primary | OR, + proxy | pp observed | pp from reporting alone |
|---|---|---|---|---|---|
| Minimum dietary diversity | PHQ-9 | 1.20 (1.03 to 1.40) | 1.14 (0.98 to 1.33) | 3.8 | |
| | GAD-7 | 1.13 (0.96 to 1.34) | 1.09 (0.93 to 1.28) | 2.6 | |
| Minimum meal frequency | PHQ-9 | 0.79 (0.67 to 0.92) | 0.73 (0.62 to 0.86) | −5.3 | |
| | GAD-7 | 0.69 (0.58 to 0.81) | 0.65 (0.54 to 0.77) | −8.5 | |
| Minimum acceptable diet | PHQ-9 | 0.95 (0.81 to 1.12) | 0.89 (0.75 to 1.05) | −0.9 | |
| | GAD-7 | 0.95 (0.80 to 1.13) | 0.91 (0.77 to 1.08) | −1.0 | |
| Egg and/or flesh food | PHQ-9 | 0.95 (0.81 to 1.10) | 0.90 (0.78 to 1.05) | −1.1 | 2.3 (1.0 to 3.5) |
| | GAD-7 | 0.94 (0.79 to 1.12) | 0.91 (0.77 to 1.08) | −1.3 | |
| Sweet beverage | PHQ-9 | 1.26 (1.10 to 1.46) | 1.26 (1.09 to 1.45) | 4.8 | 1.6 (0.7 to 2.6) |
| | GAD-7 | 1.30 (1.10 to 1.53) | 1.30 (1.10 to 1.54) | 5.4 | |
| Unhealthy food | PHQ-9 | 1.02 (0.89 to 1.18) | 0.99 (0.85 to 1.14) | 0.6 | 2.1 (0.9 to 3.4) |
| | GAD-7 | 0.93 (0.80 to 1.09) | 0.90 (0.78 to 1.05) | −1.5 | |
| Zero vegetable or fruit | PHQ-9 | 0.80 (0.69 to 0.92) | 0.83 (0.72 to 0.96) | −5.1 | −2.2 (−0.9 to −3.5) |
| | GAD-7 | 0.91 (0.78 to 1.05) | 0.94 (0.81 to 1.09) | −2.2 | |
| Exclusive breastfeeding | PHQ-9 | – | – | −8.6 | −2.1 (−0.9 to −3.3) |

**Table S13:** Rung 4 of the design ladder under alternative reporting proxies. (a) Difference in prevalence (pp per 5 points) with cluster and interviewer fixed effects, the primary covariates and the proxy (as categories); rung 3 has no proxy. P0, the original outcome-specific proxy (Section S3); P1, plain water, clear broth or soup, sweets, other solid food and chips (no sweet or sweetenable drinks; not used for UFC, which sweets and chips define); P2, plain water, clear broth or soup and other solid food; P3, number of the five wife-beating justification items answered yes; P4, number of child illness symptoms (diarrhoea, fever, cough) in the previous 2 weeks. P0–P2 count 6–23-month recall items; P3 and P4 are available at all ages. $^{\dagger}$95% design-based interval excludes zero. (b) Rung 4 minus rung 3 (pp; 95% interval from 300 Rao–Wu bootstrap replicates, drawn separately from those of Table S8, so P0 intervals can differ from that table in the last digit). Associations of each proxy with the scores are in Table S11.

*(a) Rung 4 estimate by proxy*

| Indicator | Score | Rung 3 | P0 | P1 | P2 | P3 | P4 |
|---|---|---|---|---|---|---|---|
| EBF | PHQ-9 | −8.4 | – | – | – | $-9.3^{\dagger}$ | −8.4 |
| EBF | GAD-7 | −6.1 | – | – | – | −8.9 | −6.2 |
| MixMF | PHQ-9 | 5.0 | – | – | – | 5.6 | 4.6 |
| MixMF | GAD-7 | 0.7 | – | – | – | 2.1 | −0.4 |
| CBF | PHQ-9 | −1.1 | – | – | – | −1.1 | −1.0 |
| CBF | GAD-7 | 0.5 | – | – | – | 0.3 | 0.7 |
| MDD | PHQ-9 | $4.8^{\dagger}$ | 3.3 | $4.2^{\dagger}$ | $5.2^{\dagger}$ | $4.9^{\dagger}$ | $5.4^{\dagger}$ |
| MDD | GAD-7 | 2.3 | 1.1 | 1.8 | 2.3 | 2.5 | 2.8 |
| MMF | PHQ-9 | 0.2 | −1.6 | −0.7 | 0.0 | 0.2 | 0.6 |
| MMF | GAD-7 | −1.9 | −3.4 | −2.7 | −2.3 | −1.9 | −1.6 |
| MAD | PHQ-9 | 2.2 | 0.8 | 1.7 | 2.7 | 2.3 | 2.8 |
| MAD | GAD-7 | 2.1 | 1.1 | 1.7 | 2.3 | 2.2 | 2.6 |
| EFF | PHQ-9 | −2.3 | −3.5 | −3.0 | −2.3 | −2.3 | −2.0 |
| EFF | GAD-7 | −1.8 | −2.7 | −2.4 | −2.0 | −1.9 | −1.5 |
| SwB | PHQ-9 | $6.0^{\dagger}$ | $5.7^{\dagger}$ | $5.7^{\dagger}$ | $6.1^{\dagger}$ | $6.0^{\dagger}$ | $5.7^{\dagger}$ |
| SwB | GAD-7 | $4.8^{\dagger}$ | $4.7^{\dagger}$ | $4.7^{\dagger}$ | $4.8^{\dagger}$ | $5.0^{\dagger}$ | $4.6^{\dagger}$ |
| UFC | PHQ-9 | 2.8 | 2.1 | – | 2.4 | 3.0 | 2.7 |
| UFC | GAD-7 | 1.4 | 0.9 | – | 1.0 | 1.5 | 1.4 |
| ZVF | PHQ-9 | $-5.9^{\dagger}$ | $-4.4^{\dagger}$ | $-5.5^{\dagger}$ | $-6.0^{\dagger}$ | $-5.9^{\dagger}$ | $-6.4^{\dagger}$ |
| ZVF | GAD-7 | −0.5 | 0.7 | −0.2 | −0.3 | −0.5 | −0.9 |
| BoF | PHQ-9 | 2.1 | – | – | – | 2.1 | 1.8 |
| BoF | GAD-7 | 1.4 | – | – | – | 1.5 | 1.1 |

*(b) Rung 4 minus rung 3, by proxy*

| Indicator | Score | P0 | P1 | P3 |
|---|---|---|---|---|
| MDD | PHQ-9 | −1.5 (−2.6 to −0.5)$^{\dagger}$ | −0.6 (−1.3 to 0.2) | 0.1 (−0.2 to 0.5) |
| ZVF | PHQ-9 | 1.5 (0.5 to 2.6)$^{\dagger}$ | 0.5 (−0.4 to 1.3) | 0.0 (−0.3 to 0.5) |
| MMF | GAD-7 | −1.5 (−2.6 to −0.3)$^{\dagger}$ | −0.8 (−1.9 to 0.4) | −0.1 (−0.5 to 0.4) |
| SwB | PHQ-9 | −0.2 (−0.8 to 0.3) | −0.2 (−0.8 to 0.3) | 0.0 (−0.3 to 0.5) |
| EFF | PHQ-9 | −1.2 (−2.3 to −0.3)$^{\dagger}$ | −0.7 (−1.6 to 0.3) | 0.0 (−0.3 to 0.4) |
| EBF | PHQ-9 | – | – | −0.9 (−5.4 to 1.7) |

**Table S14:** Were mothers assigned to interviewers arbitrarily within clusters? Share of within-cluster variance explained by interviewer fixed effects (unweighted, as for Figure 3 (main text)a), for the symptom scores and for characteristics that the interview cannot change, against a permutation null that shuffles interviewer labels among the women of each cluster (200 permutations; median and 95th percentile). Excess, observed minus null median (percentage points). $p$, permutation $p$-value (smallest attainable 0.005). Small clusters inflate the null in panel (b).

| | Share (%) | Null median | Null 95th pct | Excess | $p$ |
|---|---:|---:|---:|---:|---:|
| *(a) All long-questionnaire women with complete scores (19,930)* | | | | | |
| PHQ-9 score | 13.3 | 0.4 | 0.5 | 12.9 | 0.005 |
| GAD-7 score | 14.2 | 0.4 | 0.5 | 13.7 | 0.005 |
| Age | 0.4 | 0.4 | 0.5 | 0.0 | 0.438 |
| No education | 0.7 | 0.4 | 0.6 | 0.3 | 0.005 |
| Higher education | 0.6 | 0.4 | 0.5 | 0.2 | 0.010 |
| Muslim | 1.1 | 0.4 | 0.5 | 0.7 | 0.005 |
| Children ever born | 0.4 | 0.4 | 0.5 | 0.0 | 0.746 |
| Household size | 1.0 | 0.4 | 0.5 | 0.6 | 0.005 |
| Poorest wealth quintile | 1.1 | 0.4 | 0.5 | 0.6 | 0.005 |
| Richest wealth quintile | 0.7 | 0.4 | 0.6 | 0.3 | 0.005 |
| Daughter-in-law of the head | 0.5 | 0.4 | 0.5 | 0.1 | 0.139 |
| *(b) Main sample (mothers of children aged 6–23 months)* | | | | | |
| PHQ-9 score | 18.5 | 4.5 | 5.7 | 14.0 | 0.005 |
| GAD-7 score | 18.1 | 4.4 | 5.5 | 13.7 | 0.005 |
| Mother’s age | 4.4 | 4.3 | 5.5 | 0.2 | 0.403 |
| No education | 4.4 | 4.2 | 5.4 | 0.2 | 0.388 |
| Higher education | 4.4 | 4.5 | 5.8 | −0.1 | 0.562 |
| Muslim | 6.8 | 4.8 | 6.1 | 1.9 | 0.020 |
| Birth order | 3.4 | 4.3 | 5.6 | −0.9 | 0.915 |
| Household size | 4.7 | 4.4 | 5.6 | 0.4 | 0.308 |
| Poorest wealth quintile | 4.4 | 4.3 | 5.7 | 0.1 | 0.438 |
| Richest wealth quintile | 3.7 | 4.6 | 5.6 | −0.8 | 0.920 |
| Child’s age | 3.9 | 4.4 | 5.5 | −0.6 | 0.751 |
| Child is female | 6.1 | 4.3 | 5.5 | 1.8 | 0.005 |

**Table S15:** Sensitivity of the main associations (OR per 5 points). Extended covariates: husband's residence, daughter-in-law status, female head, employment, decision-making, attitudes to wife-beating, assets, bank account, facility birth, antenatal care, size at birth, current pregnancy, residence, division and interview month; child illness in the previous 2 weeks added separately. Coding: media exposure as categories and squared terms for partner age and household size. Joint: both scores in one model, with $p$ for equal coefficients. E-values for the point estimate and the confidence limit nearer the null; RV, Cinelli–Hazlett robustness value (% of residual variance of both exposure and outcome) at which the 95% interval would include zero. Primary, Extended and + illness use the children with complete extended covariates (2,500 at 6–23 months; 895 at 0–5 months), so Primary can differ from Table 2 (main text) in the second decimal.

| | | Covariates (same $n$) | | | | Joint scores | | E-value | | |
|---|---|---|---|---|---|---|---|---|---|---|
| Indicator | Score | Primary | Extended | + illness | Coding | OR | $p$ equal | Point | CI | RV (%) |
| EBF | PHQ-9 | 0.64 | 0.58 | 0.60 | 0.63 | 0.63 | 0.140 | 1.80 | 1.45 | 4.8 |
| MDD | PHQ-9 | 1.21 | 1.26 | 1.29 | 1.20 | 1.23 | 0.224 | 1.42 | 1.15 | 1.6 |
| MMF | GAD-7 | 0.68 | 0.67 | 0.68 | 0.69 | 0.68 | 0.050 | 1.70 | 1.45 | 6.5 |
| MMF | PHQ-9 | 0.78 | 0.78 | 0.78 | 0.79 | 1.01 | 0.050 | 1.50 | 1.25 | – |
| SwB | PHQ-9 | 1.27 | 1.28 | 1.27 | 1.26 | 1.14 | 0.924 | 1.50 | 1.27 | 3.1 |
| ZVF | PHQ-9 | 0.79 | 0.79 | 0.77 | 0.79 | 0.72 | 0.013 | 1.49 | 1.26 | 2.9 |

**Table S16:** Pre-exposure (negative-control) outcomes: events at or before birth that current symptoms cannot cause. Children aged 0–23 months; design-based logistic regression with the primary covariates; OR per 5-point higher score; $q$, Benjamini–Hochberg across the 8 tests.

| Outcome | $n$ | Events | PHQ-9 OR (95% CI) | $q$ | GAD-7 OR (95% CI) | $q$ |
|---|---|---|---|---|---|---|
| Early initiation of breastfeeding | 3,373 | 1,296 | 1.14 (0.99 to 1.30) | 0.239 | 1.07 (0.92 to 1.25) | 0.559 |
| Reported small at birth | 3,406 | 445 | 1.13 (0.96 to 1.33) | 0.367 | 1.10 (0.92 to 1.33) | 0.559 |
| Facility birth | 3,406 | 2,230 | 0.98 (0.84 to 1.14) | 0.768 | 1.03 (0.89 to 1.19) | 0.768 |
| Four or more antenatal visits | 3,413 | 1,430 | 1.03 (0.91 to 1.18) | 0.768 | 1.19 (1.03 to 1.38) | 0.151 |

**Table S17:** Sparse-data check for the indicators with the fewest events per parameter: maximum-likelihood (survey-weighted) and Firth (Jeffreys-prior) penalized logistic regression, OR per 5 points; design-based sandwich intervals; 25 parameters per model.

| Indicator | Score | $n$ | Events | Non-events | Per parameter | ML OR (95% CI) | Firth OR (95% CI) |
|---|---|---|---|---|---|---|---|
| EBF | PHQ-9 | 899 | 469 | 430 | 17.2 | 0.64 (0.50 to 0.82) | 0.66 (0.52 to 0.83) |
| MixMF | PHQ-9 | 899 | 185 | 714 | 7.4 | 1.09 (0.80 to 1.48) | 1.09 (0.81 to 1.46) |
| CBF | PHQ-9 | 1,554 | 1,424 | 130 | 5.2 | 0.90 (0.70 to 1.16) | 0.90 (0.71 to 1.14) |
| MixMF | GAD-7 | 899 | 185 | 714 | 7.4 | 1.05 (0.73 to 1.50) | 1.05 (0.74 to 1.48) |
| CBF | GAD-7 | 1,554 | 1,424 | 130 | 5.2 | 1.07 (0.79 to 1.44) | 1.06 (0.80 to 1.40) |

**Table S18:** Adjustment pattern for the PHQ-9–MDD association on the linear probability scale (pp per 5 points), which avoids the noncollapsibility of odds ratios. Left: covariate blocks added cumulatively, with maternal education and religion entered separately, and the estimate when each block alone is omitted from the full primary model (primary estimate 3.88). Blocks: basic demographics (maternal age and its square, child age and sex); partner (age, education); household composition (household size, children under 5); media (index 0–9); birth (birth order, twin). Right: unweighted $n$, weighted mean PHQ-9 and weighted MDD prevalence by maternal education and religion.

| Block added | pp (95% CI) | $p$ | Omitted |
|---|---|---|---|
| Score only | 3.28 (−0.03 to 6.59) | 0.052 | – |
| + basic demographics | 2.16 (−1.13 to 5.44) | 0.199 | 4.77 |
| + maternal education | 3.69 (0.45 to 6.94) | 0.026 | 3.49 |
| + religion | 3.79 (0.54 to 7.03) | 0.022 | 3.80 |
| + partner characteristics | 4.02 (0.81 to 7.24) | 0.014 | 3.74 |
| + household wealth | 4.12 (0.90 to 7.34) | 0.012 | 3.73 |
| + household composition | 4.07 (0.86 to 7.27) | 0.013 | 3.93 |
| + media exposure | 3.89 (0.70 to 7.07) | 0.017 | 4.06 |
| + birth characteristics | 3.88 (0.71 to 7.06) | 0.016 | 3.89 |

| | | $n$ | PHQ-9 | MDD % |
|---|---|---|---|---|
| Maternal education | No education | 128 | 3.49 | 21.8 |
| | Primary | 576 | 3.47 | 27.8 |
| | Secondary | 1,326 | 2.89 | 37.7 |
| | Higher | 486 | 2.37 | 53.5 |
| Religion | Muslim | 2,308 | 2.98 | 37.3 |
| | Hindu | 193 | 2.50 | 40.9 |
| | Buddhist | 9 | 3.67 | 37.2 |
| | Christian | 6 | 3.97 | 12.2 |

**Table S19:** PHQ-9 and the number of complementary-food groups (0–7, breast milk excluded), children aged 6–23 months, per 5 points. Each row treats one cut-off of the count as the outcome; for a breastfed child, MDD is equivalent to $\geq 4$. Boundary predictions: children with fitted probability $<0.001$ or $>0.999$. $q$, Benjamini–Hochberg across the seven cut-offs. A stacked model with cut-off-specific slopes did not reject equal slopes for cut-offs 1–6 ($F(5, 611) = 1.64$; $p = 0.148$); common OR 1.08 (0.93 to 1.24). [a]Unreliable: few events and many boundary predictions.

| Cut-off | Events | % | OR (95% CI) | pp | $q$ | Boundary |
|---|---:|---:|---|---:|---:|---:|
| >= 1 | 2,339 | 93.1 | 0.87 (0.60 to 1.25) | −0.9 | 0.526 | 9 |
| >= 2 | 2,017 | 80.0 | 0.92 (0.75 to 1.12) | −1.2 | 0.526 | 9 |
| >= 3 | 1,535 | 61.3 | 1.10 (0.93 to 1.30) | 1.9 | 0.469 | 0 |
| >= 4 | 989 | 39.0 | 1.20 (1.03 to 1.40) | 3.8 | 0.073 | 0 |
| >= 5 | 528 | 20.4 | 1.14 (0.95 to 1.37) | 1.9 | 0.394 | 0 |
| >= 6 | 196 | 7.3 | 1.08 (0.83 to 1.40) | 0.5 | 0.580 | 9 |
| >= 7 | 35 | 1.3 | 2.24 (1.45 to 3.46) | 1.3 | 0.002 | 166[a] |

**Table S20:** Contrasts between raw scores: standardized prevalence (%) with every mother’s score set to $a$ and to $b$, and the difference in pp. Intervals use full linearization, which also accounts for sampling of the covariate distribution; the last column gives the ratio of its standard error to the conditional delta-method standard error.

| Indicator | Score | $a$ vs $b$ | % at $a$ | % at $b$ | pp (95% CI) | SE ratio |
|---|---|---|---:|---:|---|---:|
| EBF | PHQ-9 | 0 vs 5 | 58.0 | 49.3 | −8.7 (−13.3 to −4.0) | 1.001 |
| EBF | PHQ-9 | 5 vs 10 | 49.3 | 40.7 | −8.6 (−13.2 to −4.1) | 1.002 |
| EBF | PHQ-9 | 0 vs 10 | 58.0 | 40.7 | −17.3 (−26.5 to −8.1) | 1.001 |
| MMF | GAD-7 | 0 vs 5 | 69.9 | 61.8 | −8.1 (−11.8 to −4.5) | 1.001 |
| MMF | GAD-7 | 5 vs 10 | 61.8 | 53.0 | −8.8 (−13.0 to −4.6) | 1.001 |
| MMF | GAD-7 | 0 vs 10 | 69.9 | 53.0 | −16.9 (−24.8 to −9.1) | 1.001 |
| SwB | PHQ-9 | 0 vs 5 | 28.7 | 33.4 | 4.7 (1.9 to 7.5) | 1.000 |
| SwB | PHQ-9 | 5 vs 10 | 33.4 | 38.3 | 5.0 (1.8 to 8.2) | 1.000 |
| SwB | PHQ-9 | 0 vs 10 | 28.7 | 38.3 | 9.7 (3.7 to 15.6) | 1.000 |
| ZVF | PHQ-9 | 0 vs 5 | 49.3 | 44.1 | −5.2 (−8.3 to −2.0) | 1.000 |
| ZVF | PHQ-9 | 5 vs 10 | 44.1 | 39.0 | −5.1 (−8.1 to −2.0) | 0.999 |
| ZVF | PHQ-9 | 0 vs 10 | 49.3 | 39.0 | −10.2 (−16.4 to −4.0) | 0.999 |
| MDD | PHQ-9 | 0 vs 5 | 35.3 | 39.1 | 3.8 (0.7 to 6.8) | 1.001 |
| MDD | PHQ-9 | 5 vs 10 | 39.1 | 43.0 | 3.9 (0.6 to 7.2) | 1.001 |
| MDD | PHQ-9 | 0 vs 10 | 35.3 | 43.0 | 7.7 (1.3 to 14.0) | 1.001 |

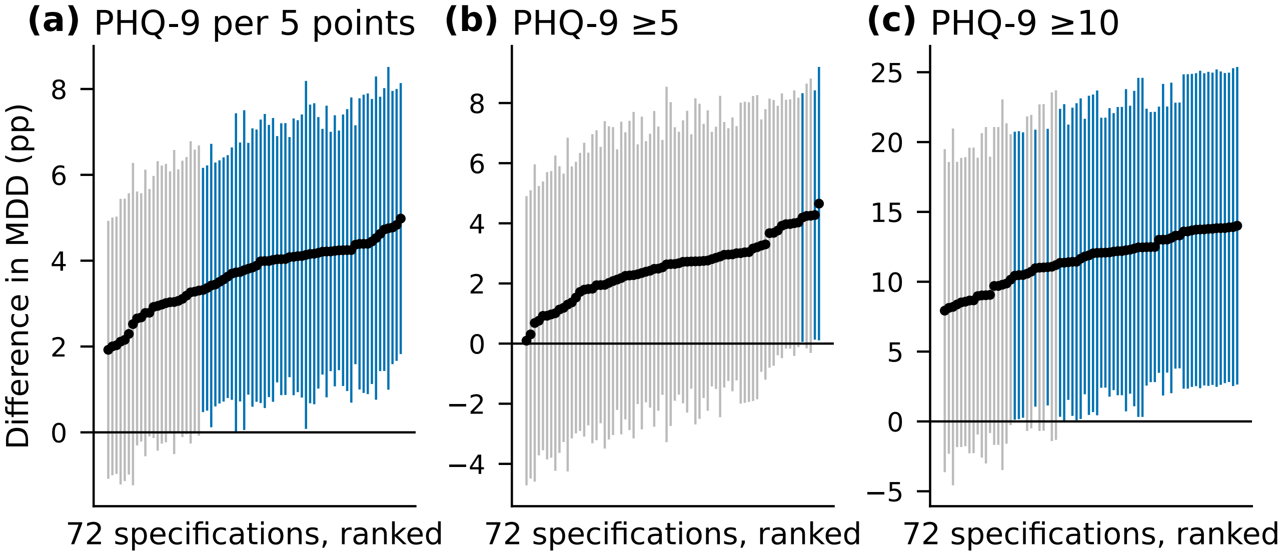

**Figure S2:** Specification curve for the PHQ-9–MDD association: estimates (dots) and 95% CIs (bars; blue where the interval excludes zero) for the 72 specifications within each exposure coding, ranked. Continuous estimates are per 5 points. Joint inference across all 216 specifications is reported in the main text (Results).

**Table S21:** Spatial models for MDD with PHQ-9 and the primary covariates. Top: BYM2 models; OR per 5 points with 95% credible interval; $\sigma$, district standard deviation (logit scale); $\phi$, share of district variance that is spatially structured; $\tau$, standard deviation of the independent cluster effect; posterior medians with 95% credible intervals; $\hat{R}$, maximum over parameters. Bottom: Spatial+ filtering of PHQ-9 with the first $k$ of the 63 non-constant Laplacian eigenvectors of the district graph (design-based logistic regression).

| Model | OR (95% CrI) | $\sigma$ | $\phi$ | $\tau$ | $\hat{R}$ |
|---|---|---|---|---|---|
| Queen graph, no cluster effect | 1.21 (1.07 to 1.38) | 0.35 (0.23 to 0.51) | 0.62 (0.11 to 0.96) | – | 1.008 |
| Queen graph + cluster effect | 1.23 (1.06 to 1.42) | 0.31 (0.16 to 0.48) | 0.60 (0.09 to 0.96) | 0.62 (0.40 to 0.81) | 1.012 |
| Queen + cluster, uniform mixing prior | 1.23 (1.06 to 1.43) | 0.32 (0.15 to 0.50) | 0.73 (0.18 to 0.99) | 0.62 (0.42 to 0.81) | 1.016 |
| Queen + cluster, survey-weighted pseudo-likelihood | 1.27 (1.09 to 1.49) | 0.27 (0.05 to 0.46) | 0.59 (0.08 to 0.96) | 0.83 (0.65 to 1.00) | 1.010 |
| 4-nearest-neighbour graph + cluster effect | 1.23 (1.07 to 1.42) | 0.31 (0.12 to 0.49) | 0.37 (0.02 to 0.89) | 0.64 (0.40 to 0.84) | 1.009 |

| $k$ | Share of eigenvectors (%) | PHQ-9 variance removed (%) | OR (95% CI) |
|---:|---:|---:|---|
| 0 | 0 | 0.00 | 1.20 (1.03 to 1.40) |
| 5 | 8 | 0.25 | 1.22 (1.05 to 1.42) |
| 10 | 16 | 0.87 | 1.22 (1.04 to 1.41) |
| 20 | 32 | 1.91 | 1.23 (1.06 to 1.44) |

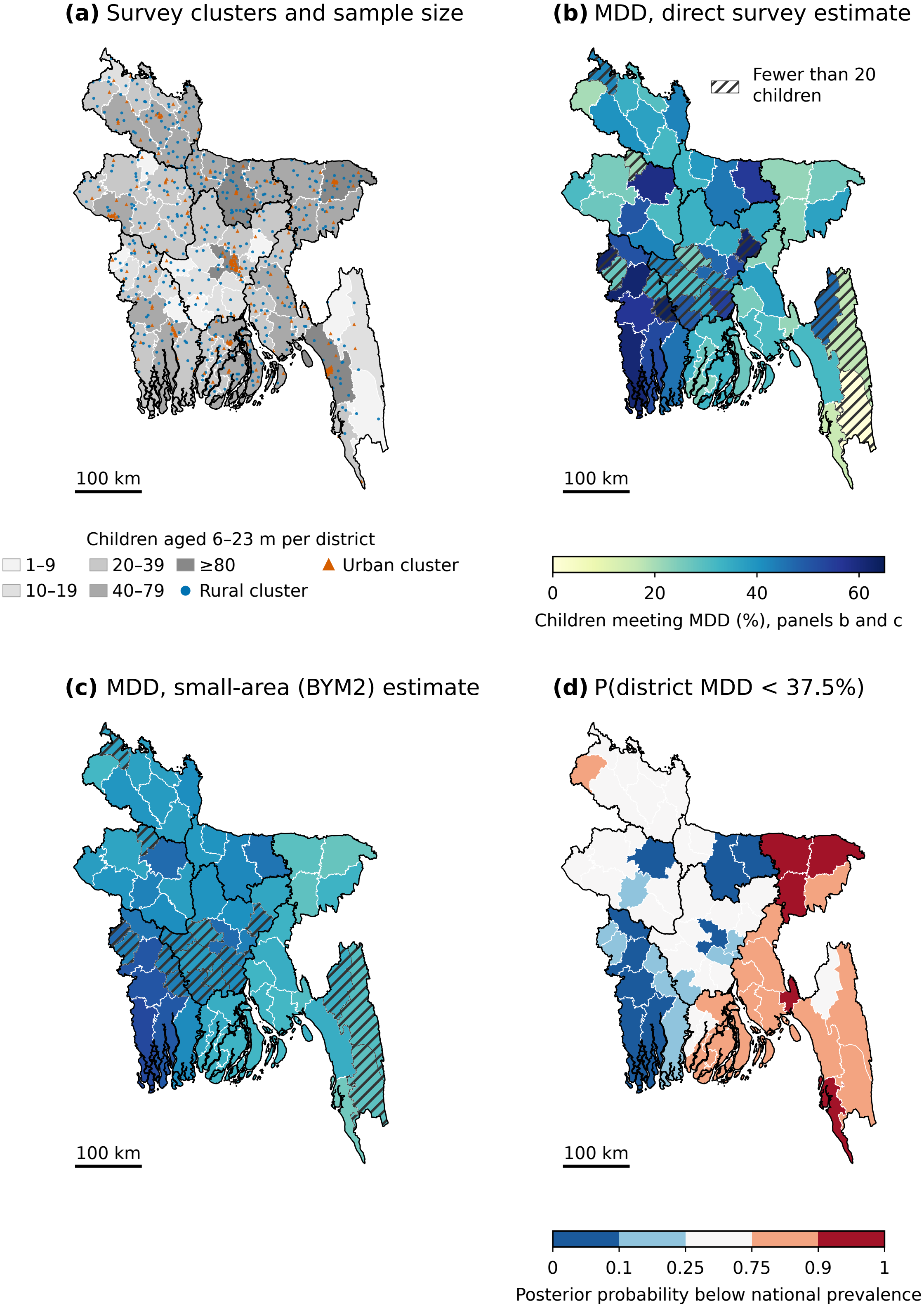

**Figure S3:** District minimum dietary diversity among children aged 6–23 months. (a) Survey clusters (displaced coordinates) and the number of children per district. (b) Direct survey estimates. (c) Small-area estimates from a BYM2 model with an independent cluster effect and an urban indicator. (d) Posterior probability that district prevalence is below the national estimate (37.5%). Hatching in (b) and (c) marks the 17 districts with fewer than 20 children, whose small-area estimates are driven mainly by spatial smoothing. With 64 districts, about three pointwise 95% intervals would exclude the national level by chance alone.

**Table S22:** District food-insecurity vulnerability (IFPRI index). Top: correlation between the index and district residual MDD effects from BYM2 models, computed from posterior means and across 2,000 posterior draws (median and 95% interval). Bottom: PHQ-9 × IFPRI interaction (ratio of OR per 5 points per SD of the index) and the index's main effect (OR per SD), design-based logistic regression.

| BYM2 model | Districts | $n$ | $r$, means | $r$, draws (95% interval) |
|---|---|---|---|---|
| Without cluster effect | all 64 | 64 | −0.46 | −0.34 (−0.53 to −0.10) |
| Without cluster effect | excluding Bandarban | 63 | −0.42 | −0.31 (−0.49 to −0.08) |
| Without cluster effect | districts with n >= 20 | 47 | −0.35 | −0.27 (−0.46 to −0.05) |
| With cluster effect | all 64 | 64 | −0.49 | −0.32 (−0.54 to −0.04) |
| With cluster effect | excluding Bandarban | 63 | −0.44 | −0.29 (−0.51 to −0.01) |
| With cluster effect | districts with n >= 20 | 47 | −0.37 | −0.26 (−0.49 to 0.02) |
| With cluster effect, uniform mixing prior | all 64 | 64 | −0.50 | −0.34 (−0.55 to −0.04) |
| With cluster effect, uniform mixing prior | excluding Bandarban | 63 | −0.45 | −0.30 (−0.51 to −0.03) |
| With cluster effect, uniform mixing prior | districts with n >= 20 | 47 | −0.37 | −0.27 (−0.49 to 0.00) |
| With cluster effect, weighted | all 64 | 64 | −0.56 | −0.34 (−0.57 to 0.03) |
| With cluster effect, weighted | excluding Bandarban | 63 | −0.50 | −0.29 (−0.54 to 0.04) |
| With cluster effect, weighted | districts with n >= 20 | 47 | −0.42 | −0.26 (−0.51 to 0.08) |

| Indicator | Score | Interaction (95% CI) | $p$ | IFPRI main effect (95% CI) |
|---|---|---|---|---|
| EBF | PHQ-9 | 0.98 (0.75 to 1.27) | 0.854 | 1.07 (0.82 to 1.39) |
| MMF | GAD-7 | 1.05 (0.88 to 1.25) | 0.559 | 0.77 (0.65 to 0.91) |
| MMF | PHQ-9 | 1.03 (0.85 to 1.23) | 0.787 | 0.78 (0.65 to 0.94) |
| SwB | PHQ-9 | 1.02 (0.88 to 1.20) | 0.762 | 0.92 (0.79 to 1.07) |
| SwB | GAD-7 | 1.10 (0.92 to 1.31) | 0.307 | 0.88 (0.76 to 1.02) |
| ZVF | PHQ-9 | 0.95 (0.81 to 1.11) | 0.542 | 1.12 (0.98 to 1.29) |
| MDD | PHQ-9 | 1.00 (0.84 to 1.18) | 0.955 | 0.82 (0.70 to 0.95) |

**Table S23:** Calibrated simulation of the design ladder: 1,000 replications per scenario. Estimates are percentage points per 5 points of the recorded score; truth is the effect of the underlying symptom score. Coverage of nominal 95% intervals. Parameter values in Section S3.3.

| Scenario | Rung | Truth | Mean est. | Bias | Emp. SD | Mean SE | Coverage | RMSE |
|---|---|---|---|---|---|---|---|---|
| 1 No artefact (null) | Pooled | 0.0 | 0.02 | 0.02 | 1.52 | 1.48 | 0.935 | 1.52 |
| | Within cluster | 0.0 | 0.04 | 0.04 | 1.88 | 1.84 | 0.930 | 1.88 |
| | Within cluster and interviewer | 0.0 | 0.05 | 0.05 | 2.03 | 1.95 | 0.934 | 2.03 |
| | + reporting proxy | 0.0 | 0.05 | 0.05 | 2.03 | 1.95 | 0.934 | 2.03 |
| 2 Community confounding (null) | Pooled | 0.0 | −1.72 | −1.72 | 1.50 | 1.49 | 0.794 | 2.28 |
| | Within cluster | 0.0 | 0.02 | 0.02 | 1.88 | 1.82 | 0.942 | 1.88 |
| | Within cluster and interviewer | 0.0 | 0.07 | 0.07 | 2.05 | 1.93 | 0.934 | 2.05 |
| | + reporting proxy | 0.0 | 0.07 | 0.07 | 2.05 | 1.93 | 0.931 | 2.05 |
| 3 Interviewer artefact (null) | Pooled | 0.0 | −1.90 | −1.90 | 1.57 | 1.48 | 0.732 | 2.47 |
| | Within cluster | 0.0 | −1.74 | −1.74 | 1.89 | 1.83 | 0.834 | 2.57 |
| | Within cluster and interviewer | 0.0 | 0.03 | 0.03 | 1.96 | 1.93 | 0.949 | 1.96 |
| | + reporting proxy | 0.0 | 0.03 | 0.03 | 1.96 | 1.93 | 0.950 | 1.96 |
| 4 Respondent reporting style (null) | Pooled | 0.0 | 1.88 | 1.88 | 1.50 | 1.48 | 0.739 | 2.40 |
| | Within cluster | 0.0 | 2.17 | 2.17 | 1.90 | 1.84 | 0.779 | 2.88 |
| | Within cluster and interviewer | 0.0 | 2.43 | 2.43 | 2.03 | 1.95 | 0.739 | 3.17 |
| | + reporting proxy | 0.0 | 1.31 | 1.31 | 2.11 | 2.00 | 0.885 | 2.48 |
| 5 True effect, no artefact | Pooled | −5.0 | −4.36 | 0.64 | 1.45 | 1.47 | 0.929 | 1.58 |
| | Within cluster | −5.0 | −4.35 | 0.65 | 1.88 | 1.83 | 0.922 | 1.99 |
| | Within cluster and interviewer | −5.0 | −4.91 | 0.09 | 2.05 | 1.94 | 0.939 | 2.05 |
| | + reporting proxy | −5.0 | −4.91 | 0.09 | 2.05 | 1.94 | 0.939 | 2.06 |
| 6 True effect and all artefacts | Pooled | −5.0 | −5.61 | −0.61 | 1.48 | 1.47 | 0.926 | 1.60 |
| | Within cluster | −5.0 | −3.44 | 1.56 | 1.84 | 1.81 | 0.861 | 2.41 |
| | Within cluster and interviewer | −5.0 | −1.95 | 3.05 | 1.94 | 1.91 | 0.645 | 3.61 |
| | + reporting proxy | −5.0 | −3.35 | 1.65 | 2.03 | 1.97 | 0.867 | 2.61 |

**Table S24:** Sensitivity of the simulation to its assumptions (500 surveys per cell; same design as Table S23). (a) Proxy reliability: bias (pp) on each rung and the share of the rung-3 bias that rung 4 removes. (b) Artefact strength (bias, pp; scenarios 2–4 of Table S23 with the strength varied). (c) A proxy that also counts real feeding breadth with loading $\delta$ (true effect +5 pp per 5 points through feeding breadth): mean estimates (pp) and rung 4 minus rung 3. (d) Mothers sorted to the visiting team's interviewers by a household factor that raises symptoms (1 point per SD) and lowers the outcome (4 pp per SD), with noise $\tau$ in the sorting (random: as in Table S23); no interviewer artefact; mean estimates (pp) and rung 3 minus rung 2.

| Setting | Scenario | Rung 1 | Rung 2 | Rung 3 | Rung 4 | Summary |
|---|---|---|---|---|---|---|
| *(a) Proxy reliability; summary = share of rung-3 bias removed* | | | | | | |
| 0.25 | Reporting only (null) | 1.82 | 2.07 | 2.35 | 1.80 | 0.24 |
| 0.25 | True effect −5 + all artefacts | −0.65 | 1.61 | 3.10 | 2.43 | 0.22 |
| 0.50 | Reporting only (null) | 1.88 | 2.15 | 2.40 | 1.31 | 0.45 |
| 0.50 | True effect −5 + all artefacts | −0.65 | 1.45 | 3.01 | 1.64 | 0.46 |
| 0.75 | Reporting only (null) | 1.98 | 2.24 | 2.40 | 0.64 | 0.74 |
| 0.75 | True effect −5 + all artefacts | −0.63 | 1.51 | 2.93 | 0.72 | 0.76 |
| 0.90 | Reporting only (null) | 1.78 | 2.14 | 2.35 | 0.26 | 0.89 |
| 0.90 | True effect −5 + all artefacts | −0.70 | 1.46 | 2.92 | 0.25 | 0.92 |
| *(b) Artefact strength* | | | | | | |
| community $g_c$ = 0.03 | | −0.90 | −0.07 | −0.11 | −0.11 | |
| community $g_c$ = 0.06 | | −1.80 | −0.08 | −0.08 | −0.07 | |
| community $g_c$ = 0.12 | | −3.43 | 0.06 | 0.01 | 0.01 | |
| interviewer $g_v$ = 0.03 | | −0.92 | −0.83 | 0.03 | 0.03 | |
| interviewer $g_v$ = 0.06 | | −1.78 | −1.60 | 0.11 | 0.11 | |
| interviewer $g_v$ = 0.12 | | −3.62 | −3.30 | 0.10 | 0.10 | |
| reporting $g_r$ = 0.02 | | 0.82 | 0.91 | 1.02 | 0.49 | |
| reporting $g_r$ = 0.04 | | 1.91 | 2.25 | 2.51 | 1.42 | |
| reporting $g_r$ = 0.08 | | 3.69 | 4.20 | 4.72 | 2.53 | |
| *(c) Proxy loading $\delta$ on real feeding; summary = rung 4 − rung 3* | | | | | | |
| 0.0 | True diet effect +5 | 4.35 | 4.45 | 4.99 | 4.99 | 0.00 |
| 0.0 | True diet effect +5 + reporting | 5.86 | 6.07 | 6.80 | 5.98 | −0.83 |
| 0.0 | Reporting only (null) | 1.89 | 2.21 | 2.49 | 1.37 | −1.12 |
| 0.3 | True diet effect +5 | 4.29 | 4.31 | 4.86 | 4.52 | −0.34 |
| 0.3 | True diet effect +5 + reporting | 5.81 | 6.07 | 6.82 | 4.65 | −2.18 |
| 0.3 | Reporting only (null) | 1.78 | 2.07 | 2.30 | 1.16 | −1.13 |
| 0.5 | True diet effect +5 | 4.40 | 4.49 | 5.01 | 3.99 | −1.01 |
| 0.5 | True diet effect +5 + reporting | 5.73 | 6.02 | 6.82 | 2.90 | −3.92 |
| 0.5 | Reporting only (null) | 1.82 | 2.11 | 2.38 | 1.24 | −1.14 |
| 0.7 | True diet effect +5 | 4.37 | 4.38 | 4.93 | 2.86 | −2.07 |
| 0.7 | True diet effect +5 + reporting | 5.80 | 6.06 | 6.87 | 0.42 | −6.44 |
| 0.7 | Reporting only (null) | 1.78 | 2.06 | 2.34 | 1.25 | −1.09 |
| *(d) Assignment of mothers to interviewers; summary = rung 3 − rung 2* | | | | | | |
| random | Confounder only (null) | −1.97 | −2.23 | −2.51 | – | −0.28 |
| random | True effect −5 + confounder | −6.21 | −6.50 | −7.27 | – | −0.77 |
| sorted, noise $\tau$=2.0 | Confounder only (null) | −1.86 | −2.06 | −2.03 | – | 0.03 |
| sorted, noise $\tau$=2.0 | True effect −5 + confounder | −6.38 | −6.43 | −7.11 | – | −0.68 |
| sorted, noise $\tau$=1.0 | Confounder only (null) | −1.89 | −2.04 | −1.49 | – | 0.56 |
| sorted, noise $\tau$=1.0 | True effect −5 + confounder | −6.38 | −6.49 | −6.55 | – | −0.06 |
| sorted, noise $\tau$=0.0 | Confounder only (null) | −1.88 | −2.03 | −0.51 | – | 1.52 |
| sorted, noise $\tau$=0.0 | True effect −5 + confounder | −6.27 | −6.49 | −5.63 | – | 0.86 |

### S6 Comparison with earlier studies

**Table S25:** Studies of maternal depressive or anxiety symptoms and child feeding cited in this paper. Direction refers to feeding quality as each study's authors framed it.

| Study | Setting and design | Children | Symptom measure | Feeding outcome | Direction |
|---|---|---|---|---|---|
| Woldetensay et al. [18] | Rural south-west Ethiopia; birth cohort | Infants | PHQ-9 (pre- and postnatal) | Infant feeding practice index | Worse feeding |
| Rahman et al. [19] | Rural Pakistan; prospective cohort | Infants | Perinatal depression | Exclusive breastfeeding | Worse (earlier cessation) |
| Miller et al. [20] | Rural Nepal; cross-sectional | 23–66 months | Depression screen | Dietary diversity | Worse (lower diversity) |
| Wemakor and Iddrisu [21] | Northern Ghana; cross-sectional ($n = 200$) | 6–23 months | Depression screen | MDD (4 of 7), MMF, MAD | No association |
| Kalam et al. [22] | Rural western Kenya; pooled trial baselines ($n = 690$) | 6–25 months | CES-D; parenting stress | Dietary diversity | No clear association |
| Emerson et al. [23] | Eastern DR Congo; cross-sectional | 2.6–5.6 years | HSCL-25; trauma scale | Dietary diversity, meal frequency | Better (higher diversity and frequency) |
| Jaman et al. [24] (preprint) | Bangladesh, BDHS 2022 | Under 2 years | PHQ-9, GAD-7 | IYCF indicators (bivariate) | Worse meal frequency |
| Khalid et al. [25] | Bangladesh, Lesotho, Mozambique, Nepal; DHS 2022–24 | Mothers | DHS depression items | Breastfeeding (exposure) | Breastfeeding inversely associated with symptoms |
| Sparling et al. [26] | Rural north-east Bangladesh; trial data | Women (own diet) | Depression screen | Food security, women's diet | Depression with food insecurity and lower diversity |
| This study | Bangladesh, BDHS 2022 | 0–23 months | PHQ-9, GAD-7 | Eleven 2021 indicators | Worse EBF, more sweet drinks; fewer with no vegetable or fruit; higher MDD (unresolved) |
